# Changes in serotype-specific pneumococcal carriage, multiple serotype carriage, and pneumococcal density following PCV10 introduction in Viet Nam: a secondary analysis of a cluster-randomised trial

**DOI:** 10.64898/2026.11.30.26369288

**Authors:** Kaige Dong, Billy J Quilty, Michiko Toizumi, Hien Anh Thi Nguyen, Lien Thuy Le, Chihiro Iwasaki, Kim Mai Huynh, Hoang Huy Le, Trieu Bao Nguyen, Hung Thai Do, Monica L Nation, Casey Pell, Jason Hinds, Belinda D Ortika, Kim Mulholland, Duc-Anh Dang, Catherine Satzke, Lay-Myint Yoshida, Stefan Flasche

**Affiliations:** Charité Center for Global Health, Charité - Universitätsmedizin Berlin, Berlin, Germany; Department of Pediatric Infectious Diseases, Institute of Tropical Medicine, Nagasaki University, Nagasaki, Japan; School of Tropical Medicine and Global Health, Nagasaki University, Nagasaki, Japan; Department of Bacteriology, National Institute of Hygiene and Epidemiology, Hanoi, Viet Nam; Department of Microbiology and Immunology, Pasteur Institute in Nha Trang, Viet Nam; Graduate School of Biomedical Sciences, Nagasaki University, Nagasaki, Japan; Infection, Immunity and Global Health, Murdoch Children’s Research Institute, Melbourne, Australia; Institute for Infection and Immunity, City St George’s, University of London, London, United Kingdom; BUGS Bioscience, London Bioscience Innovation Centre, London, United Kingdom; Department of Paediatrics, The University of Melbourne, Melbourne, Australia; Department of Infectious Disease Epidemiology, London School of Hygiene and Tropical Medicine, London, United Kingdom; Department of Microbiology and Immunology, Peter Doherty Institute for Infection and Immunity, The University of Melbourne, Melbourne, Australia; Centre for Mathematical Modelling of Infectious Diseases, London School of Hygiene and Tropical Medicine, London, United Kingdom

## Abstract

**Background:** Pneumococcal vaccination of infants leads to ecological replacement of vaccine-targeted serotypes by non-vaccine serotypes, but it remains unclear how dominant and minority serotypes contribute to serotype replacement. We assessed post-PCV10 serotype replacement among young children in Nha Trang, Viet Nam, and the robustness of replacement estimates to alternative analytical approaches.

**Methods:** We analysed seven pneumococcal carriage surveys from October 2016 to July 2022 among children aged 4-24 months in a PCV10 scheduling trial. Microarray serotyping identified dominant and minority serotypes. A unified Bayesian framework estimated serotype-specific carriage prevalence and adjusted prevalence ratios (aPRs) post-vaccination based on serotype-specific density. We also compared four allocation approaches for dominant and minority serotypes within multiple serotype carriage. Primary comparisons were between October 2016 and October 2019.

**Findings:** Between October 2016 and July 2022, 18,899 children aged 4-24 months were enrolled across seven surveys. Overall carriage was 29.2% in October 2016 and 28.9% in October 2019. By October 2019, PCV10 serotype carriage declined from 12.7% to 1.8% (aPR 0.13 [95% CrI 0.10-0.18]), whereas non-PCV10 serotype carriage increased from 16.5% to 27.1% (aPR 1.69 [1.52-1.89]). Multiple serotype carriage prevalence declined from 4.3% to 2.9% (aPR 0.66 [0.49-0.87]). Among children with multiple serotype carriage, non-PCV10-only carriage increased from 34.1% to 82.5%. Serotypes 15B/C, 15A, and 23A together increased from 4.0% to 57.9% of non-PCV10 serotype carriage. If carried, non-PCV10 serotype density was 56% higher in October 2019 than in October 2016.

**Interpretation:** PCV10 introduction was accompanied by selective expansion of non-PCV10 serotypes 15B/C, 15A, and 23A, restructuring of multiple serotype carriage, and increased density of non-PCV10 serotype carriage.

**Funding:** Gates Foundation

**Research in context:** *Evidence before this study:* We searched PubMed and Embase (from Jan 1, 2000 to Sep 1, 2026), without language restrictions, for studies of pneumococcal carriage following pneumococcal conjugate vaccine introduction, using combinations of the following terms: “*Streptococcus pneumoniae*”, “pneumococc*”, “pneumococcal conjugate vaccine”, “PCV”, “carriage”, “colonisation”, “serotype replacement”, “effect”, “multiple serotype carriage”, “co-colonisation”, “dominant”, “minority”, “subdominant” and “pneumococcal density”. Of 842 records screened, we found 79 studies that assessed the change in pneumococcal carriage following PCV introduction or switches among healthy or general child populations, of which nine used laboratory methods with high sensitivity for detection of multiple carriage and an analytic approach that accounts for that. All nine counted each detected serotype as present and considered children carrying both vaccine and non-vaccine serotypes to contribute to both groups. Four microarray-based reports from Mongolia, Lao PDR, and Nepal distinguished dominant from minority serotypes before and after PCV introduction. Reports from Fiji, Mongolia, and Lao PDR estimated serotype-specific density but analysed it as a separate outcome. However, we found no study that took serotype-specific density into account for serotype-specific replacement estimates or that systematically assessed the differences in analytic approaches for dominant and minority serotypes.

*Added value of this study:* Using 18,753 nasopharyngeal swabs collected across seven carriage surveys within a cluster-randomised PCV10 trial in Nha Trang, Viet Nam, and sensitive microarray serotyping, we characterised post-PCV10 changes in pneumococcal carriage at population and within-carrier levels at a detail that has not been reported before. To capture this detail and ensure comparability to other approaches, we developed and applied a novel Bayesian framework integrating multiple serotype carriage, relative abundance, and pneumococcal density to assess how dominant and minority serotypes shape estimates of replacement. We showed that PCV10 introduction was accompanied by highly selective expansion of non-PCV10 serotypes, particularly 15B/C, 15A, and 23A. Multiple serotype carriage became less frequent and shifted markedly towards non-PCV10-only carriage, and non-PCV10 serotype density increased among carriers.

*Implications of all the available evidence:* PCV-associated serotype replacement is highly selective and can involve substantial restructuring of multiple serotype carriage and density of carriage. How co-carried serotypes are detected and accounted for analytically can influence estimates of serotype-specific replacement and thus its link with replacement disease, particularly in settings where multiple serotype carriage is frequent.

## Introduction

Despite the success of pneumococcal conjugate vaccines (PCVs), *Streptococcus pneumoniae* (the pneumococcus) remains a leading contributor to childhood morbidity and mortality worldwide, with the highest burden among children aged <5 years in low- and middle-income countries.^1^ Following PCV introduction at high coverage, vaccine serotype colonisation and disease decreased substantially, but the vacated ecological niche has been swiftly filled by non-vaccine serotypes, offsetting some of the health gains from preventing vaccine serotype disease, a process known as serotype replacement.^2^ The extent and serotype composition of replacement vary across settings, making it difficult to predict which non-vaccine serotypes will expand after changes in PCV use.^3,4^

Young children commonly carry more than one pneumococcal serotype simultaneously, creating within-host communities in which serotypes compete and coexist.^5,6^ However, traditional single-colony culture-based methods under-detect minority serotypes and therefore obscure changes in multiple serotype carriage. High-resolution and high-throughput methods such as DNA microarray can detect co-carried serotypes and quantify their relative abundance, allowing changes in dominant and minority serotypes to be characterised within carriers.^7,8^ This increased resolution also raises the question of how co-carried serotypes should be represented when estimating serotype-specific carriage at the population level.

Pneumococcal density complements carriage prevalence by quantifying pneumococcal load among carriers. Density may vary between vaccine and non-vaccine serotype carriage, and between single and multiple serotype carriage.^9,10^ Higher density has been associated with respiratory infection and pneumonia,^11^ and may increase transmission potential by promoting bacterial shedding.^12^ However, how pneumococcal density contributes to post-PCV serotype replacement remains unclear.

Using seven cross-sectional carriage surveys conducted before and after PCV10 introduction in Nha Trang, Viet Nam, we characterised changes in pneumococcal carriage, multiple serotype carriage, and pneumococcal density among children aged 4-24 months. We examined how dominant and minority serotypes contributed to post-PCV10 replacement and assessed the robustness of replacement estimates to alternative approaches for incorporating co-carried serotypes and carriage density.

## Methods

### Study design and participants

Seven cross-sectional pneumococcal carriage surveys were conducted between 2016 and 2022 in the 27 communes of Nha Trang City, Viet Nam, as part of a pneumococcal vaccine scheduling trial (ClinicalTrials.gov, NCT02961231).^13^ PCV10 was introduced in February 2017 in 24 communes with a catch-up campaign for children aged <3 years. Surveys were conducted before vaccination in October 2016 (baseline) and after introduction in June 2017, November 2017, October 2018, October 2019, October 2020, and July 2022. Each survey aimed to recruit 60 infants aged 4 to 11 months and 60 toddlers aged 14 to 24 months from each commune as well as their caregivers. The present analysis was restricted to children aged 4-24 months in the 24 vaccinated communes and pooled intervention arms because previous analyses found little difference between schedules in their ability to control PCV10 serotype carriage.^14,15^ Caregivers were excluded because of their low prevalence of overall pneumococcal carriage and multiple serotype carriage.^15^

Pneumococci were detected by quantitative real-time PCR targeting the *lytA* gene. Carriage density was determined using the average cycle threshold (Ct) value with reference to a plasmid standard and was reported as log_10_ genome equivalents per millilitre (log_10_ GE per mL). Serotyping was performed using microarray (Senti-SP v1.5, BUGS Bioscience, London, UK), the most sensitive method for detecting multiple serotype carriage.^7^ Multiple serotype carriage was defined as detection of more than one pneumococcal serotype in the same sample, including non-encapsulated pneumococci (appendix p 4). The trial design, laboratory procedures and primary outcomes are described in more detail elsewhere.^13–15^

### Definition of serotype-specific carriage prevalence in the presence of multiple serotype carriage

To account for multiple serotype carriage, we defined allocation-based serotype-specific prevalence as the sum of individual contributions to each detected serotype divided by the total number of children sampled: 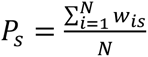, where *N* is the number of children sampled in population subgroup of interest. *w_is_* ≥ 0 is the contribution of sample *i* to serotype *s*. We compared four approaches: (i) dominant serotype approach, only the dominant serotype detected in each sample is considered; (ii) equal share approach, each detected serotype in a sample is weighted equally; (iii) relative abundance approach, *w_is_* was assigned based on the microarray-derived relative abundance *θ_is_* of each detected serotype; (iv) serotype-specific density approach, *w_is_* was determined by the estimated density of the detected serotype (total pneumococcal density multiplied by *θ_is_*) relative to the mean total pneumococcal density among carriers.

Approaches i-iii only differ in how they allocate multiple serotype carriage across the detected serotypes. Approach iv was used for the primary analysis, as it provides a density-informed measure of each serotype’s contribution to population-level carriage by accounting for variation in bacterial load, while the other three approaches assessed the robustness of replacement estimates. PCV10 serotype (1, 4, 5, 6B, 7F, 9V, 14, 18C, 19F, and 23F) and non-PCV10 serotype (all other serotypes, including non-encapsulated pneumococci) carriage prevalence were calculated by summing corresponding serotype-specific prevalences. Detailed equations and a worked example (Table S1) are provided in the appendix (pp 4-5, 12).

### Outcomes

The primary outcome of this study was carriage prevalence of PCV10 and non-PCV10 serotypes, comparing October 2019 with the pre-vaccination baseline survey in October 2016. Secondary outcomes were serotype-specific carriage prevalence, the prevalence and serotype composition of multiple serotype carriage, and pneumococcal density among carriers.

### Statistical analysis

Overall and multiple serotype carriage prevalence were estimated using a Bayesian multinomial-logit model for the number of detected serotypes (none, one, two, or three). Among children with multiple serotype carriage, composition was classified as PCV10-only, non-PCV10-only, or mixed, with mixed carriage divided into PCV10-dominant and non-PCV10-dominant according to the serotype with the highest relative abundance, and corresponding proportions were estimated using the same framework.

Allocation-based serotype-specific carriage prevalence was estimated using a unified Bayesian framework. The serotype-specific density approach was treated as the full density-informed model, in which serotype-specific prevalence was informed jointly by predicted overall carriage prevalence, serotype composition among carriers, and total pneumococcal density among carriers. Overall carriage prevalence was modelled in all sampled children using Bayesian logistic regression. Among carriers, serotype composition was modelled across serotype categories using Bayesian fractional multinomial-logit regression, and total pneumococcal density was modelled using lognormal regression with indicators for carriage involving at least two and at least three detected serotypes. The other three approaches used the same framework without density weighting. Full model details and priors are provided in the appendix (pp 5-10, Table S2).

Prevalence ratios for vaccine-associated changes were estimated by comparing posterior estimates at each post-PCV10 survey with October 2016 baseline survey. Adjusted models included confounders selected a priori from a directed acyclic graph (Figure S1): age, maternal education, household income, household size, regular contact with children aged <5 years, trial arm, and severe chronic illness (presence of any severe chronic, non-congenital illness or medical condition). Unless mentioned otherwise, we reported unadjusted prevalence estimates and adjusted prevalence ratios (aPRs) from the serotype-specific density approach between October 2016 and October 2019. Later surveys were interpreted descriptively because they occurred during the COVID-19 pandemic period with generally lower pneumococcal carriage.

Changes in total, PCV10 serotype, and non-PCV10 serotype density were evaluated using separate adjusted lognormal regression models among carriers. Models included survey round, indicators for carriage of at least two and at least three detected serotypes, and the same prespecified adjustment variables as the prevalence models. Adjusted median density ratios were estimated for each post-PCV10 survey relative to October 2016 after marginal standardisation. An additional density model assessed interactions between survey round and the number of detected serotypes (appendix p 11).

All estimates are reported as posterior medians with 95% credible intervals (CrIs).

### Sensitivity analyses

We conducted four sensitivity analyses. First, we compared the overall carriage prevalence, multiple serotype carriage prevalence and pneumococcal density across trial arms to assess whether arms could be pooled. Second, we reclassified serotype 6A as a vaccine-associated type to account for partial cross-protection by PCV10 as observed in parts of the trial and elsewhere.^14,16^ Third, we repeated the analyses using a presence-based approach, as in previous carriage studies,^17,18^ in which each detected serotype counted as present irrespective of whether it was dominant or minority, such that the sum of PCV10 and non-PCV10 serotype carriage prevalence could exceed the overall pneumococcal carriage prevalence (appendix p 10). Fourth, to assess whether differences among approaches might become more pronounced with frequent multiple serotype carriage, we evaluated two illustrative simulations assuming 70% overall carriage, multiple serotype carriage in 50% of carriers, informed by high-carriage settings.^19,20^ The first was based on resampling the Nha Trang data with higher probability to sample carriers (higher overall carriage and multiple serotype carriage), whereas the second simulated post-vaccine non-PCV10 replacement concentrated among minority serotypes (appendix pp 10-11).

All statistical analyses and data visualisations were performed using R version 4.5.2, Stan and the R package pneumoalloc.

### Ethics approval

This analysis was approved by the ethical review board of Charité - Universitätsmedizin Berlin (EA4/037/25). The underlying trial was approved by the Institutional Review Boards of the Ministry of Health, Viet Nam (4875/QD-BYT), and Nagasaki University (15120149). Written informed consent was obtained from the parents or guardians of the participants.

## Results

Across the seven cross-sectional surveys between October 2016 and July 2022, 18,899 children aged 4-24 months were enrolled from the 24 intervention communes of Nha Trang, Viet Nam. Pneumococcal carriage was determined in 18,894 (99.97%) of 18,899 participants. Of the 5382 samples positive for pneumococci, 141 (2.62%) were excluded from the analyses because serotype could not be determined, leaving 18,753 (99.23%) samples for analysis. Participant characteristics were similar across surveys and have been described previously.^14,15^

Before PCV10 introduction, in October 2016, overall pneumococcal carriage prevalence was 29.2% (95% CrI 27.5-30.9), and multiple serotype carriage prevalence was 4.3% (95% CrI 3.6-5.1) (Figure 1A, Table S3). PCV10 serotype carriage prevalence was 12.7% (95% CrI 11.5-13.9), with 19F, 6B and 23F the most common vaccine serotypes in October 2016. Non-PCV10 serotype carriage prevalence was 16.5% (95% CrI 15.2-17.9), and 6A was the most common non-PCV10 serotype, with a prevalence of 13.2% (95% CrI 12.0-14.5), followed by NT2 (1.5% [1.1-2.0]) and 19A (0.6% [0.4-0.9]) (Table S4).

**Figure 1.**
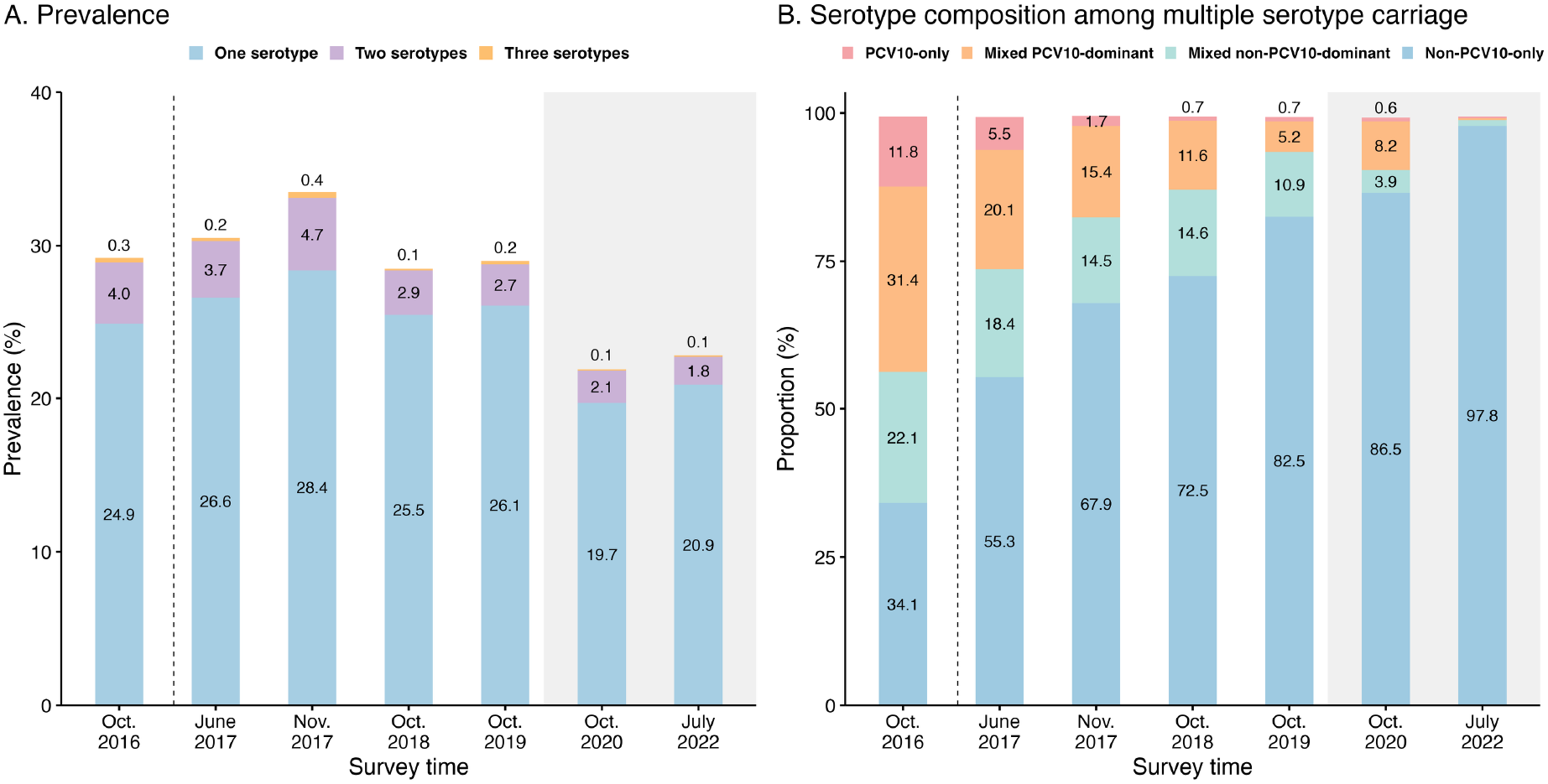
Pneumococcal multiple serotype carriage shifted towards non-PCV10-only serotype combinations after PCV10 introduction. (A) Prevalence of pneumococcal carriage by carriage state across seven surveys among children aged 4-24 months. Bars show the prevalence of children carrying one, two or three serotypes. (B) Serotype composition among children with multiple serotype carriage. Bars show the proportion of multiple serotype samples classified as PCV10-only, mixed PCV10-dominant, mixed non-PCV10-dominant, or non-PCV10-only. Dominance in mixed carriage was defined by the serotype with the highest microarray-derived relative abundance. In both panels, the vertical dashed line indicates PCV10 introduction, and the grey shaded region denotes the COVID-19 pandemic period.

Among children with multiple serotype carriage, non-PCV10-only carriage and mixed non-PCV10-dominant carriage accounted for 34.1% (95% CrI 25.9-42.8) and 22.1% (95% CrI 15.6-29.9), respectively (Table S3). Non-PCV10 serotypes accounted for 58.2% (95% CrI 49.4-66.6) of carriage among children with multiple serotype carriage, with 6A and NT2 the most common serotypes (Table S5). The most prevalent dominant and minority serotypes among multiple serotype carriage were 6A, 19F, and NT2 (Figure S2).

Median pneumococcal density among carriers was 5.87 log_10_ GE per mL (IQR 4.81-6.69) in October 2016, with similar densities for PCV10 serotype and non-PCV10 serotype carriage. Median density was 6.22 log_10_ GE per mL (IQR 5.41-6.83) among children with two-serotype carriage and 5.81 log_10_ GE per mL (IQR 4.70-6.67) among those with single-serotype carriage (Table S3).

After PCV10 introduction and before the COVID-19 pandemic, overall pneumococcal carriage remained broadly similar to baseline, at 28.9% (95% CrI 27.2-30.7) in October 2019 (Figure 1A). Multiple serotype carriage prevalence remained low and declined to 2.9% (95% CrI 2.3-3.5) by October 2019 (aPR 0.66 [95% CrI 0.49-0.87]) (Table S6).

The composition of multiple serotype carriage changed more markedly than its prevalence: the proportion of non-PCV10-only carriage increased to 82.5% (95% CrI 73.0-89.9) by October 2019 (Figure 1B), with a 135% increase (adjusted proportion ratio 2.35 [95% CrI 1.82-3.13]), compared with October 2016. By contrast, PCV10-only carriage declined to 0.7% (95% CrI 0.1-3.5), and mixed PCV10-dominant carriage decreased by 84% (adjusted proportion ratio 0.16 [95% CrI 0.05-0.38]) (Table S7). By October 2019, non-PCV10 serotypes accounted for 97.0% (95% CrI 92.3-99.2) of carriage among children with multiple serotype carriage (adjusted proportion ratio 1.81 [95% CrI 1.50-2.29]) (Figure S3), with NT2, 6A, and 15A increasingly dominant (Figure S2). Among children with multiple serotype carriage involving 15A, 15B/C, or 23A, these expanding non-PCV10 serotypes were generally the most abundant serotypes in the respective samples (Figure S4).

PCV10 serotype carriage declined sharply after vaccine introduction, whereas non-PCV10 serotype carriage increased to occupy the ecological niche. By October 2019, PCV10 serotype carriage had declined to 1.8% (95% CrI 1.3-2.3), an 87% reduction (aPR 0.13 [0.10-0.18]), whereas non-PCV10 serotype carriage had increased to 27.1% (95% CrI 25.4-28.7), a 69% increase (aPR 1.69 [95% CrI 1.52-1.89]) (Figure 2).

**Figure 2.**
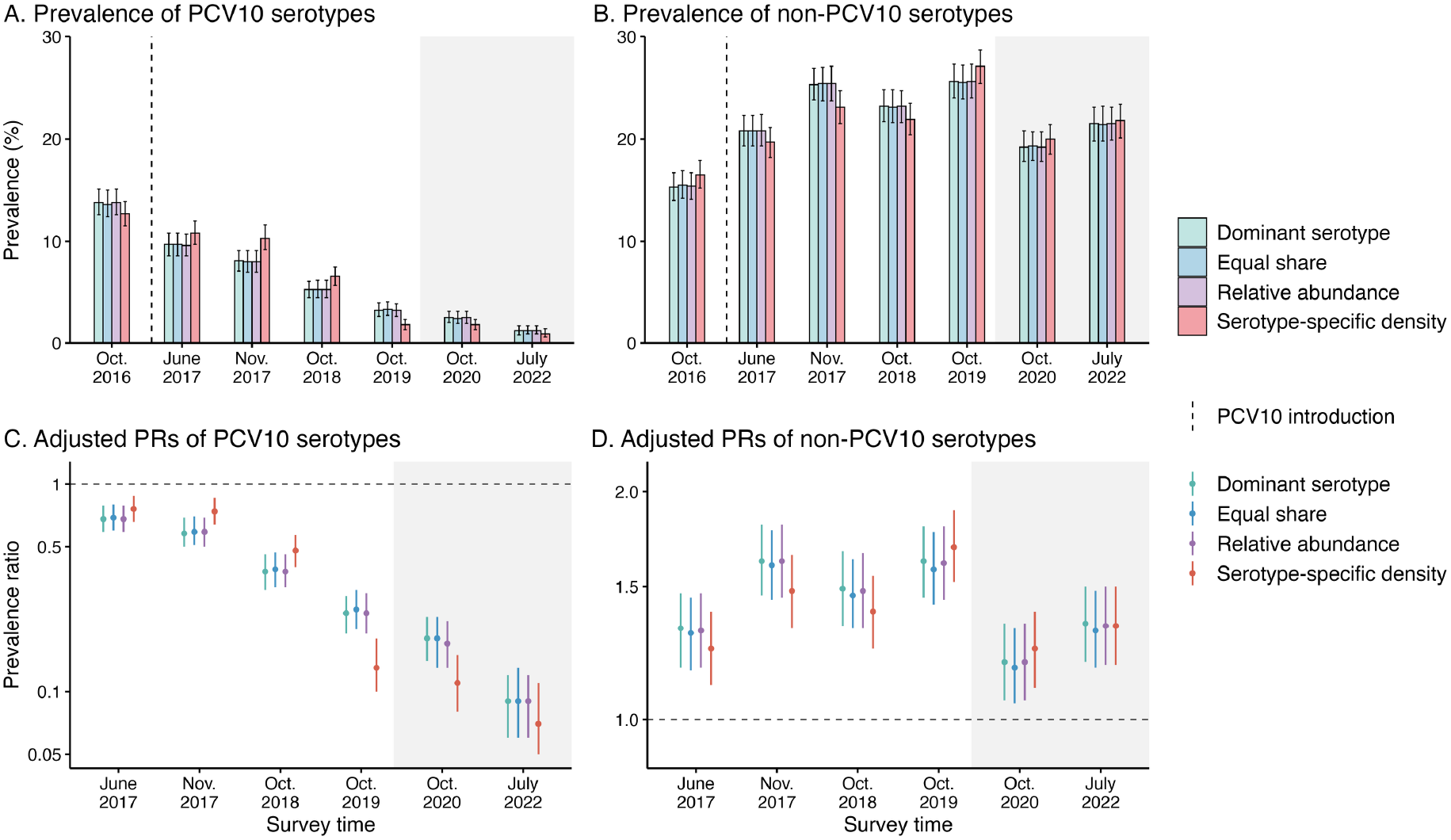
PCV10 serotype carriage declined sharply while non-PCV10 serotype carriage expanded across allocation approaches for multiple serotype carriage. Carriage prevalence of (A) PCV10 serotypes and (B) non-PCV10 serotypes from October 2016 to July 2022 among children aged 4-24 months, estimated using four approaches to account for multiple serotype carriage. Adjusted prevalence ratios (aPRs) for (C) PCV10 serotypes and (D) non-PCV10 serotypes are shown for each post-PCV10 survey compared with the October 2016 baseline survey. The y-axes in panels C and D are displayed on a log_10_ scale. Bars and points represent posterior medians, and error bars represent 95% credible intervals. The vertical dashed line indicates PCV10 introduction, and the grey shaded region denotes the COVID-19 pandemic period.

Following PCV10 introduction, non-PCV10 serotype replacement was disproportionately large for some serotypes. Serotype 15A increased first, from 0.3% (95% CrI 0.1-0.5) in October 2016 to 2.0% (95% CrI 1.5-2.5) in June 2017. This was followed by increases in 15B/C and 23A, which reached 3.3% (95% CrI 2.7-4.0) and 0.8% (95% CrI 0.5-1.1), respectively, in November 2017. By October 2019, carriage prevalence had increased to 9.1% (95% CrI 8.1-10.2) for 15B/C, 4.1% (95% CrI 3.4-5.0) for 15A, and 2.4% (95% CrI 1.8-3.0) for 23A, corresponding to 23.06-fold (95% CrI 13.22-44.64), 18.21-fold (95% CrI 9.31-38.97), and 103.11-fold (95% CrI 17.03-1532.24) increases relative to October 2016, respectively (Figure 3). Together, these three serotypes accounted for 4.0% (95% CrI 2.5-6.2) of non-PCV10 serotype carriage in October 2016 and 57.9% (95% CrI 54.3-61.4) by October 2019. Serotype 6A remained one of the most prevalent serotypes in October 2019 with a prevalence of 6.6% (95% CrI 5.7-7.6), corresponding to a 44% reduction relative to October 2016 (aPR 0.56 [95% CrI 0.47-0.67]). Serotype 19A remained uncommon, at 0.6% (95% CrI 0.4-0.9) in October 2016 and 0.3% (95% CrI 0.1-0.5) in October 2019, with no evidence of a change between surveys (aPR 0.64 [95% CrI 0.26-1.49]).

**Figure 3.**
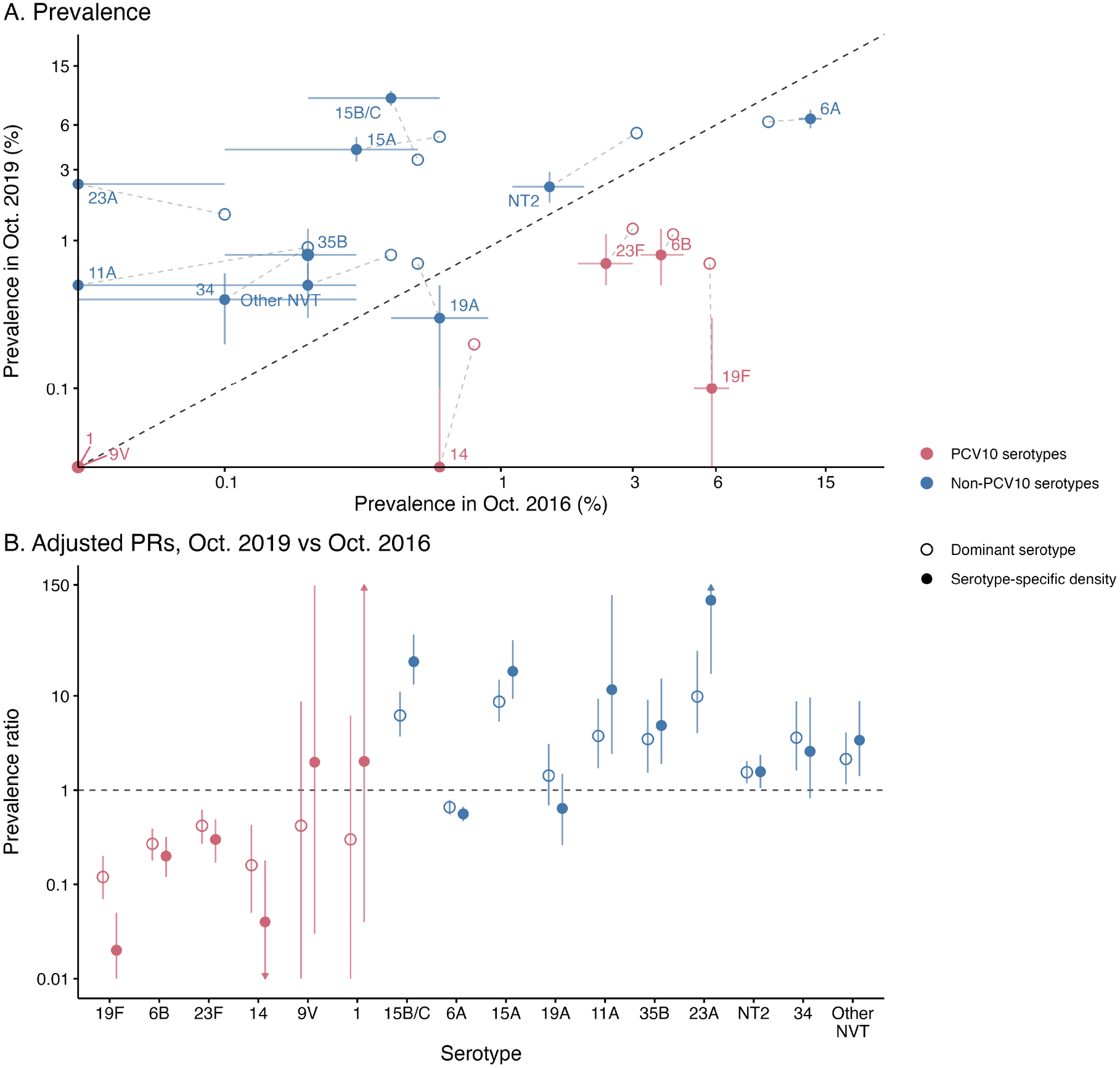
Serotype replacement after PCV10 introduction was concentrated among selected non-PCV10 serotypes. (A) Serotype-specific carriage prevalence among children aged 4-24 months in October 2016 and October 2019, estimated using the dominant serotype and serotype-specific density approaches. The diagonal dashed line indicates equal prevalence in the two surveys. Light-grey dotted lines connect estimates for the same serotype obtained using the two approaches. (B) Adjusted prevalence ratios (aPRs) comparing October 2019 with October 2016 for individual pneumococcal serotypes. The horizontal dashed line indicates no change from baseline (aPR = 1). Points represent posterior medians and error bars represent 95% credible intervals. Arrowheads indicate 95% CrIs extending beyond the displayed y-axis range. Open circles indicate estimates from the dominant serotype approach, and filled circles indicate estimates from the serotype-specific density approach. PCV10 serotypes are shown in red and non-PCV10 serotypes in blue. Both axes in panel A and the y-axis in panel B are shown on a log_10_ scale.

Pneumococcal density varied during the study period, although the observed density distributions for all pneumococci, PCV10 serotypes and non-PCV10 serotypes overlapped substantially (Figure 4). Adjusted non-PCV10 serotype density was higher in October 2019 than in October 2016 (adjusted median density ratio 1.56 [95% CrI 1.10-2.24]) (Table S8). Across survey rounds, density was 135% higher in two-serotype than in single-serotype carriage (adjusted median density ratio 2.35 [95% CrI 1.84-3.00]), with no clear evidence of a difference in pneumococcal density between three-serotype and single-serotype carriage (adjusted median density ratio 1.22 [95% CrI 0.47-3.16]) (Figure 4D). The survey interaction density model provided no clear evidence that the association between carriage multiplicity and pneumococcal density varied across survey rounds (Table S9).

**Figure 4.**
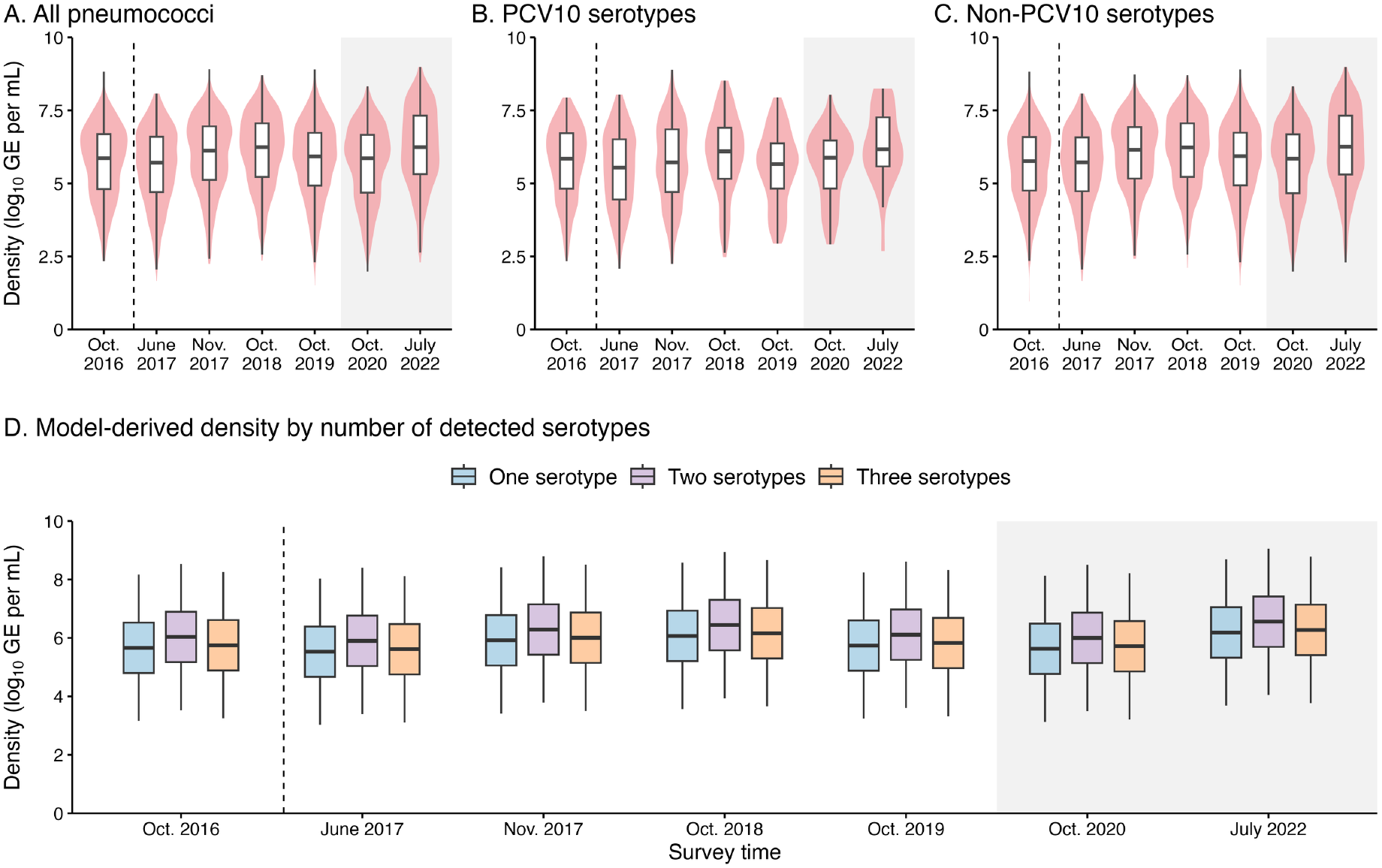
Pneumococcal density varied across surveys and was higher in multiple serotype carriage. Carriage density (log_10_ genome equivalents [GE] per mL) among children aged 4-24 months is shown by survey round for (A) all pneumococci, (B) PCV10 serotypes, and (C) non-PCV10 serotypes. (D) Total pneumococcal density estimated by the adjusted lognormal density model is shown by survey and the number of detected serotypes. Violin width represents the estimated density distribution. Embedded box plots show the interquartile range (IQR), with the horizontal line indicating the median. Whiskers extend to the maximum and minimum values within 1.5 times the IQR. The vertical dashed line indicates PCV10 introduction, and the grey shaded region represents the COVID-19 pandemic period.

Estimates from the dominant serotype, equal share, and relative abundance approaches were qualitatively similar to those from our primary approach based on serotype-specific density (Figures 2, 3, S5 and S6). The three density-agnostic approaches produced closely aligned estimates of PCV10 serotype, non-PCV10 serotype and serotype-specific carriage prevalence, whereas density weighting yielded larger increases for some expanding serotypes, particularly 15B/C, 23A and 15A (Figure 3).

In the sensitivity analyses, overall pneumococcal carriage prevalence, multiple serotype carriage prevalence, and pneumococcal density were similar across intervention arms, supporting pooling of the arms (Table S10).

When 6A was reclassified as a vaccine-associated type, PCV10+6A-type carriage declined from 25.9% (95% CrI 24.4-27.5) in October 2016 to 8.4% (95% CrI 7.4-9.5) in October 2019 (aPR 0.34 [95% CrI 0.29-0.39]), whereas carriage of the remaining non-PCV10 serotypes increased from 3.3% (95% CrI 2.7-4.0) to 20.4% (95% CrI 18.9-21.9) over the same period (aPR 6.00 [95% CrI 4.80-7.55]) (Figure S7).

The presence-based analysis also produced the same direction of change as the allocation-based analyses but a smaller estimated increase in non-PCV10 carriage than the serotype-specific density approach (Figure S8).

In the empirical-resampling simulation, all approaches showed the same direction of change, but estimated magnitudes differed more than in the observed Nha Trang data, with greater divergence for some individual serotypes (Figure S9). Divergence was greater in the structured minority-replacement scenario, in which aPRs ranged from 1.52 (95% CrI 1.30-1.76) to 2.47 (95% CrI 2.11-2.92) for non-PCV10 serotype carriage across four approaches (Figure S10).

## Discussion

In Nha Trang, Viet Nam, PCV10 introduction was associated with a marked decline in PCV10 serotype carriage that by October 2019 was largely offset by increased non-PCV10 serotype carriage, particularly serotypes 15B/C, 15A, and 23A. Multiple serotype carriage became less frequent and shifted towards non-PCV10-only carriage, while non-PCV10 serotype density increased among carriers. These findings were robust to alternative specifications of carriage prevalence, although density weighting changed the magnitude of some serotype-specific estimates, and differences among approaches were more pronounced in the illustrative high-multiple serotype carriage simulations.

The concentration of replacement in serotypes 15B/C, 15A, and 23A indicates that non-PCV10 serotypes differed in their capacity to occupy the niche vacated by vaccine serotypes. Their expansion may reflect serotype-specific heterogeneity in acquisition, duration of carriage, and competitive fitness.^21^ Such selective replacement has also been reported in other settings, although the specific serotypes involved differed.^17,22,23^ Serotype 19A remained uncommon, contrasting with settings such as Kenya and Belgium, where 19A became a major replacement serotype.^24,25^ Conversely, the observed decline in 6A prevalence is consistent with previously reported cross-protection from the 6B component of PCV10. However, the smaller reduction in 6A than 6B, together with the persistence of 6A as one of the most prevalent serotypes after PCV10 introduction, suggests that this cross-protection was less potent than the protection offered by the vaccine against included serotypes.^14,16^

The composition of multiple serotype carriage also changed substantially following PCV10 introduction. Before vaccination, approximately two-thirds of multiple serotype carriage involved PCV10 serotypes. By October 2019, non-PCV10-only carriage predominated (82.5%), commonly involving NT2, 6A, and 15A. In contrast, a cohort study in Nepal reported persistence of vaccine serotypes as subdominant types following PCV10 introduction.^23^ High-resolution serotyping enabled us to characterise these changes in dominant and minority serotypes, which conventional single-isolate analyses would capture incompletely.

Density analyses provided a complementary view of post-PCV10 pneumococcal ecology. Among carriers, non-PCV10 serotype density increased post-PCV introduction and two-serotype carriage had consistently higher density than single serotype carriage. These findings suggest that replacement involved not only changes in which serotypes were detected but also some changes in the distribution of bacterial load across serotype groups and carriage states.^23^ Incorporating density into the allocation of co-carried serotypes yielded larger estimated increases for some expanding non-PCV10 serotypes, particularly 15B/C, 15A, and 23A, than approaches without density weighting. These differences reflect variation in bacterial load among carriers, which influences the estimated contribution of individual serotypes to population-level carriage. However, density among carriers is not a direct measure of transmission potential and may be influenced by host factors and greater detection of minority serotypes at higher total density.^6^ As carriage density has previously been associated with disease severity,^26,27^ density-informed replacement estimates may help elucidate the link between replacement and pneumococcal carriage and disease. Serotypes 15B/C, 15A and 23A generally have a lower propensity to cause disease in children, and thus the use of PCV10 in this setting is likely to have substantially reduced overall pneumococcal disease incidence.^28,29^

Our findings also have implications for the design and analysis of pneumococcal carriage studies. In Nha Trang, where multiple serotype carriage was uncommon, the dominant serotype approach, which corresponds to the conventional single-colony serotyping, produced broadly similar estimates of replacement to approaches that also accounted for minority serotypes. Conventional culture-based serotyping methods, such as the WHO standard method,^30^ may therefore be sufficient for monitoring broad patterns of vaccine-associated serotype replacement in comparable settings. However, these methods substantially underestimate multiple serotype carriage, and the PneuCarriage project showed that most serotyping methods could not accurately detect minority serotypes.^7,30^ Our illustrative simulations suggest that differences among analytical approaches may become more pronounced in settings with frequent multiple serotype carriage. Detecting and accounting for minority serotypes may therefore be especially important for characterising replacement in such settings.

Our study has several limitations. First, despite the largely unparalleled statistical power of this study, serotype-specific estimates were imprecise for rare serotypes and uncommon multiple serotype carriage. Second, serotype-specific density was inferred from total pneumococcal density and microarray-derived relative abundance rather than measured independently. This assumes that relative abundance is proportional to the genome concentration of each serotype and may introduce additional uncertainty for low abundance serotypes. Third, our models did not account for clustering of children within communes.

Repeated surveys in the same communes and adjustment for trial arm may have reduced the influence of stable between-commune differences on estimated prevalence ratios. However, accounting for within-commune correlation could have increased the estimated uncertainty, particularly for rare serotypes. Finally, the uncommon multiple serotype carriage in Nha Trang limited differences among allocation approaches. The magnitude of differences among approaches elsewhere is likely to depend on the composition, relative abundance, and density of co-carried serotypes.

In conclusion, the close monitoring of pneumococcal carriage in this trial gave the opportunity to study serotype replacement in detail. Following PCV10 introduction in Nha Trang, Viet Nam, substantial reductions in vaccine-serotype carriage were accompanied by selective expansion of non-vaccine serotypes, particularly 15B/C, 15A, and 23A. Multiple serotype carriage became less frequent and shifted towards non-PCV10-only carriage in the 2.5 years after PCV introduction, while non-PCV10 serotype density increased among carriers. Our findings highlight the importance of considering multiple serotype carriage, relative abundance, and pneumococcal density when trying to understand serotype replacement while also illustrating that in many situations a more cost-effective and pragmatic approach can be warranted.

## Data Availability

De-identified participant data that underlie the results reported in this article will be made available on reasonable request to the corresponding author (KD).

## Additional information

### Contributors

SF and L-MY contributed equally to this work as joint senior authors. KD, BJQ, SF, and L-MY conceived and designed the study. MT, HATN, LTL, CI, KMH, HHL, TBN, HTD, CS, MLN, CP, JH, and BDO collected data and performed laboratory analysis. KD, BJQ, and SF performed statistical analysis. KD, BJQ, SF, L-MY, KM, and CS interpreted the data. KD, SF, and L-MY wrote the original draft. All authors reviewed and edited the manuscript. L-MY, KM, SF, and D-AD handled project administration and funding acquisition. KD, BJQ, SF, MT, and L-MY directly accessed and verified the underlying data reported in the manuscript. All authors had full access to all the data in the study and accept responsibility for submitting for publication. All authors approved the final version of the manuscript for submission.

### Data sharing

De-identified participant data that underlie the results reported in this article will be made available on reasonable request to the corresponding author (KD). Analysis code can be found at: https://github.com/lvyihongning/PCV10-Serotype-replacement-Vietnam. Our models are implemented in the R package pneumoalloc (version 0.1.0), available at: https://github.com/lvyihongning/pneumoalloc.

## Acknowledgements

We would like to thank the children who participated and the parents who gave consent for their participation in this trial; the staff of the National Institute of Hygiene and Epidemiology, the Pasteur Institute in Nha Trang, the Khanh Hoa Health Service, Khanh Hoa General Hospital in Nha Trang, Murdoch Children’s Research Institute, and Nagasaki University for their support in conducting this trial. This study was supported by the Gates Foundation (OPP1139859). The Nha Trang population cohort study is supported by the Japan Program for Infectious Diseases Research and Infrastructure, Japan Agency for Medical Research and Development (JP21wm0125006). The Murdoch Children’s Research Institute is supported by the Victorian Government’s Operational Infrastructure Support Program. KD is supported by China Scholarship Council PhD scholarship (No. 202306100036). SF and BJQ were supported by the Einstein Foundation (EPP-BUA-2022-697). The MCRI authors were supported in part by the National Health and Medical Research Council (NHMRC) Centre of Research Excellence for Pneumococcal Disease Control in the Asia-Pacific (GNT1196415).

## References

1. GBD 2023 Lower Respiratory Infections and Antimicrobial Resistance Collaborators. Global burden of lower respiratory infections and aetiologies, 1990-2023: a systematic analysis for the Global Burden of Disease Study 2023. Lancet Infect Dis 2026; 26(4): 343–61.

2. Weinberger DM, Malley R, Lipsitch M. Serotype replacement in disease after pneumococcal vaccination. Lancet 2011; 378(9807): 1962–73.

3. Hanquet G, Krizova P, Dalby T, et al. Serotype Replacement after Introduction of 10-Valent and 13-Valent Pneumococcal Conjugate Vaccines in 10 Countries, Europe. Emerg Infect Dis 2022; 28(1): 137–8.

4. Garcia Quesada M, Peterson ME, Bennett JC, et al. Serotype distribution of remaining invasive pneumococcal disease after extensive use of ten-valent and 13-valent pneumococcal conjugate vaccines (the PSERENADE project): a global surveillance analysis. Lancet Infect Dis 2025; 25(4): 445–56.

5. Shen P, Lees JA, Bee GCW, Brown SP, Weiser JN. Pneumococcal quorum sensing drives an asymmetric owner-intruder competitive strategy during carriage via the competence regulon. Nat Microbiol 2019; 4(1): 198–208.

6. Howard LM, Huang X, Chen W, et al. Association between nasopharyngeal colonization with multiple pneumococcal serotypes and total pneumococcal colonization density in young Peruvian children. Int J Infect Dis 2023; 134: 248–55.

7. Satzke C, Dunne EM, Porter BD, Klugman KP, Mulholland EK, PneuCarriage project group. The PneuCarriage Project: A Multi-Centre Comparative Study to Identify the Best Serotyping Methods for Examining Pneumococcal Carriage in Vaccine Evaluation Studies. PLoS Med 2015; 12(11): e1001903.

8. Dhoubhadel BG, Yasunami M, Yoshida LM, et al. A novel high-throughput method for molecular serotyping and serotype-specific quantification of *Streptococcus pneumoniae* using a nanofluidic real-time PCR system. J Med Microbiol 2014; 63(Pt 4): 528–39.

9. Rodrigues F, Danon L, Morales-Aza B, et al. Pneumococcal Serotypes Colonise the Nasopharynx in Children at Different Densities. PLoS One 2016; 11(9): e0163435.

10. Jagne I, von Mollendorf C, Wee-Hee A, Ortika B, Satzke C, Russell FM. A systematic review of pneumococcal conjugate vaccine impact on pneumococcal nasopharyngeal colonisation density in children under 5 years of age. Vaccine 2023; 41(19): 3028–37.

11. Vu HT, Yoshida LM, Suzuki M, et al. Association between nasopharyngeal load of *Streptococcus pneumoniae*, viral coinfection, and radiologically confirmed pneumonia in Vietnamese children. Pediatr Infect Dis J 2011; 30(1): 11–8.

12. Mitsi E, Nikolaou E, Goncalves A, et al. RSV and rhinovirus increase pneumococcal carriage acquisition and density, whereas nasal inflammation is associated with bacterial shedding. Cell Host Microbe 2024; 32(9): 1608–20 e4.

13. Yoshida LM, Flasche S, Mulholland K, et al. Evaluation of the effect of reduced-dose pneumococcal conjugate vaccine schedules on vaccine serotype carriage in children and their caretakers in a naive population in Vietnam: Protocol for a cluster randomized non-inferiority trial. Gates Open Res 2023; 7: 110.

14. Yoshida LM, Toizumi M, Nguyen HAT, et al. Effect of a Reduced PCV10 Dose Schedule on Pneumococcal Carriage in Vietnam. N Engl J Med 2024; 391(21): 1992–2002.

15. Quilty BJ, Toizumi M, Nguyen HAT, et al. Sustained and indirect effects of PCV10 reduced-dose schedules on pneumococcal carriage in Viet Nam: a long-term follow-up of a cluster-randomised controlled trial. Lancet Infect Dis 2026; 26(9): 925–38.

16. Nisar MI, Jehan F, Shahid S, et al. Serotype-specific effectiveness against pneumococcal carriage and serotype replacement after ten-valent Pneumococcal Conjugate Vaccine (PCV10) introduction in Pakistan. PLoS One 2022; 17(1): e0262466.

17. von Mollendorf C, Mungun T, Ulziibayar M, et al. Effect of pneumococcal conjugate vaccine six years post-introduction on pneumococcal carriage in Ulaanbaatar, Mongolia. Nat Commun 2024; 15(1): 6577.

18. Dunne EM, Satzke C, Ratu FT, et al. Effect of ten-valent pneumococcal conjugate vaccine introduction on pneumococcal carriage in Fiji: results from four annual cross-sectional carriage surveys. Lancet Glob Health 2018; 6(12): e1375–e85.

19. Britton KJ, Pickering JL, Pomat WS, et al. Lack of effectiveness of 13-valent pneumococcal conjugate vaccination against pneumococcal carriage density in Papua New Guinean infants. Vaccine 2021; 39(38): 5401–9.

20. Kamng’ona AW, Hinds J, Bar-Zeev N, et al. High multiple carriage and emergence of *Streptococcus pneumoniae* vaccine serotype variants in Malawian children. BMC Infect Dis 2015; 15: 234.

21. Lewnard JA, Hanage WP. Making sense of differences in pneumococcal serotype replacement. Lancet Infect Dis 2019; 19(6): e213–e20.

22. Shrestha S, Gurung M, Amatya P, et al. Effect of the of 10-valent pneumococcal conjugate vaccine in Nepal 4 years after introduction: an observational cohort study. Lancet Glob Health 2022; 10(10): e1494–e504.

23. Domai FM, Shrestha D, Shrestha RK, et al. Non-Vaccine Serotype Replacement and Subdominant Persistence of Vaccine Types in Nepalese Infants Following PCV10 Introduction. Vaccines (Basel) 2026; 14(1): 73.

24. Hammitt LL, Etyang AO, Morpeth SC, et al. Effect of ten-valent pneumococcal conjugate vaccine on invasive pneumococcal disease and nasopharyngeal carriage in Kenya: a longitudinal surveillance study. Lancet 2019; 393(10186): 2146–54.

25. Wouters I, Desmet S, Van Heirstraeten L, et al. How nasopharyngeal pneumococcal carriage evolved during and after a PCV13-to-PCV10 vaccination programme switch in Belgium, 2016 to 2018. Euro Surveill 2020; 25(5): 1900303.

26. Carr OJJ, Vilivong K, Bounvilay L, et al. Nasopharyngeal Pneumococcal Colonization Density Is Associated With Severe Pneumonia in Young Children in the Lao People’s Democratic Republic. J Infect Dis 2022; 225(7): 1266–73.

27. Baggett HC, Watson NL, Deloria Knoll M, et al. Density of Upper Respiratory Colonization With *Streptococcus pneumoniae* and Its Role in the Diagnosis of Pneumococcal Pneumonia Among Children Aged <5 Years in the PERCH Study. Clin Infect Dis 2017; 64(suppl_3): S317–S27.

28. Lochen A, Truscott JE, Croucher NJ. Analysing pneumococcal invasiveness using Bayesian models of pathogen progression rates. PLoS Comput Biol 2022; 18(2): e1009389.

29. Gallagher KE, Odiwour F, Bottomley C, et al. Serotype-specific pneumococcal invasiveness: a global meta-analysis of paired estimates of disease incidence and carriage prevalence. Lancet Microbe 2026; 7(3): 101301.

30. Satzke C, Turner P, Virolainen-Julkunen A, et al. Standard method for detecting upper respiratory carriage of *Streptococcus pneumoniae*: updated recommendations from the World Health Organization Pneumococcal Carriage Working Group. Vaccine 2013; 32(1): 165–79.

