## Supplementary appendix for "Changes in serotype-specific pneumococcal carriage, multiple serotype carriage, and pneumococcal density following PCV10 introduction in Viet Nam: a secondary analysis of a cluster-randomised trial"

**Affiliations**

Corresponding author: Kaige Dong, Charité Center for Global Health, Charité - Universitätsmedizin Berlin, Charitéplatz 1, 10117 Berlin, Germany; kaige.dong@charite.de; Phone: +4915560733018

### Contents


- Supplementary Methods ... 4
  - Laboratory methods ... 4
  - Definition of serotype-specific carriage prevalence in the presence of multiple serotype carriage ... 4
  - Overview of the unified Bayesian framework ... 5
  - Sensitivity analyses ... 10
  - Interaction between carriage multiplicity and pneumococcal density ... 11
- **Table S1. Hypothetical worked example illustrating four approaches for allocating serotype-specific carriage contributions and the presence-based approach in a population of 10 children.** ... 12
- **Table S2. Prior distributions for model parameters.** ... 13
- **Table S3. Pneumococcal carriage prevalence for overall and multiple serotype carriage among all children, composition among children with multiple serotype carriage, and carriage density among carriers in October 2016.** ... 14
- **Table S4. Pneumococcal carriage prevalence for PCV10 serotypes, non-PCV10 serotypes and individual serotypes among all children across four approaches in October 2016.** ... 15
- **Table S5. Pneumococcal carriage proportion for PCV10 serotypes, non-PCV10 serotypes and individual serotypes among children with multiple serotype carriage across four approaches in October 2016.** ... 16
- **Table S6. Unadjusted (PR) and adjusted (aPR) prevalence ratios for overall and multiple serotype carriage for each post-PCV10 survey compared with the October 2016 survey.** ... 17
- **Table S7. Unadjusted and adjusted proportion ratios for serotype composition among children with multiple serotype carriage for each post-PCV10 survey compared with the October 2016 survey.** ... 18
- **Table S8. Unadjusted and adjusted median density ratios for all pneumococci, PCV10 serotype, and non-PCV10 serotype density among carriers in each post-PCV10 survey compared with the October 2016 survey.** ... 19
- **Table S9. Survey-specific unadjusted and adjusted pneumococcal density ratios, and ratios of density ratios relative to October 2016, comparing two-serotype with single-serotype carriage, three-serotype with single-serotype carriage, and three-serotype with two-serotype carriage among pneumococcal carriers, estimated using the survey-by-carriage multiplicity interaction model.** ... 20
- **Table S10. Pneumococcal carriage prevalence among all children and overall density among carriers in each trial arm from October 2016 to July 2022.** ... 21
- **Figure S1. Directed acyclic graph of the association between PCV10 vaccination status (exposure) and pneumococcal carriage (outcome).** ... 22
- **Figure S2. Distribution of dominant and minority serotypes among children with multiple serotype carriage in October 2016 and October 2019.** ... 23
- **Figure S3. PCV10 serotype carriage declined and non-PCV10 serotype carriage became predominant among children with multiple serotype carriage across allocation approaches.** ... 24
- **Figure S4. Relative abundance of common serotypes varied over time among children with multiple serotype carriage but showed no consistent shift in within-host dominance.** ... 25
- **Figure S5. Serotype-specific replacement patterns were consistent under dominant serotype and equal share allocation approaches.** ... 26
- **Figure S6. Serotype-specific replacement patterns were consistent under dominant serotype and relative abundance allocation approaches.** ... 27
- **Figure S7. Reclassifying serotype 6A as a vaccine-associated type showed a consistent decline in vaccine-associated carriage and expansion of the remaining non-PCV10 serotypes.** ... 28
- **Figure S8. Presence-based analysis produced temporal patterns consistent with the four allocation approaches.** ... 29
- **Figure S9. Estimated serotype replacement differed more across analytical approaches in an empirical-resampling high-carriage, high multiple serotype carriage simulation.** ... 30

**Figure S10. Estimated serotype replacement differed more across analytical approaches when post-PCV non-PCV10 replacement was concentrated among minority serotypes.** ..... 31

References ..... 32

### Supplementary Methods

#### Laboratory methods

Detailed laboratory methods have been described previously.[1,2] Briefly, nasopharyngeal samples were collected from the study participants following the WHO recommendation.[3] DNA was extracted from nasopharyngeal samples with a QIAcube HT instrument (QIAmp 96 DNA QIAcube HT Kit; Qiagen) and screened for the *S. pneumoniae* gene *lytA* by real-time polymerase chain reaction assay at the Pasteur Institute in Nha Trang. Pneumococcal carriage density was determined using the average cycle threshold (Ct) value with reference to a plasmid standard and is reported as $\log_{10}$ genome equivalents per millilitre ($\log_{10}$ GE per mL). Pneumococcus-positive and equivocal samples were cultured, and extracted DNA was transported to the Murdoch Children’s Research Institute for serotype determination by molecular microarray analysis (Senti-SP, version 1.5; BUGS Bioscience). Laboratory procedures were consistent across all survey rounds. PCV10 serotypes were defined as 1, 4, 5, 6B, 7F, 9V, 14, 18C, 19F, and 23F. All other serotypes, including non-encapsulated pneumococci, were classified as non-PCV10 serotypes. Multiple serotype carriage was defined as detection of more than one pneumococcal serotype in the same sample, including non-encapsulated pneumococci.

#### Definition of serotype-specific carriage prevalence in the presence of multiple serotype carriage

As mentioned in the main text, the detailed equations of each approach are as follows. The contributions of each serotype to prevalence can be calculated, determined by alternative definitions of $w_{is}$:

i. Dominant serotype approach, only the dominant serotype detected in each sample is considered:

$$w_{is} = \begin{cases} 1, if\ \theta_{is} > \theta_{ik} \forall_{k \neq s} \\ 0, otherwise \end{cases}$$

where $\theta_{is}$ is the microarray-derived relative abundance of serotype $s$, with relative abundances summing to 1 within each carrier. Note that serotype detection based on single colony picks defaults to this approach.

ii. Equal share approach, each detected serotype in a sample is weighted equally:

$$w_{is} = \begin{cases} \dfrac{1}{n_i}, n_i = \sum_s 1_{\theta_{is}} \\ 0, if\ n_i = 0 \end{cases}$$

where $1_{\theta_{is}}$ is 1, if $\theta_{is} > 0$ and 0 otherwise, $n_i$ is the number of detected serotypes in a sample $i$.

iii. Relative abundance approach, $w_{is}$ was assigned based on the microarray-derived relative abundance of each detected serotype:

$$w_{is} = \theta_{is}$$

iv. Serotype-specific density approach, $w_{is}$ is determined by the estimated density of the detected serotype relative to the mean total pneumococcal density among carriers:

$$w_{is} = \theta_{is} \Theta_i \frac{\sum_{i,s} \theta_{is}}{\sum_i \Theta_i} = \theta_{is} \frac{\Theta_{\mathrm{i}}}{\overline{\Theta}}$$

where $\Theta_i$ is the density of sample $i$, and $\overline{\Theta}$ the arithmetic mean pneumococcal density among carriers in the corresponding survey.

Approaches i-iii only differ in how they allocate multiple serotype carriage across the detected serotypes. Under approach iv, the contribution of a detected serotype can be less than or greater than 1, depending on its density relative to the mean pneumococcal density among carriers. The overall carriage prevalence $\mathrm{P} = \sum_s P_s$ is the same under all four allocation approaches, but the serotype-specific prevalence differs.

#### Overview of the unified Bayesian framework

We estimated serotype-specific carriage prevalence ($P_s$) within a unified Bayesian framework comprising overall pneumococcal carriage prevalence and serotype composition among carriers, with the serotype-specific density approach additionally incorporating pneumococcal density. For serotype $s$ in survey round $t$, the marginal serotype-specific prevalence was defined as follows:

$$P_s(t) = \frac{1}{N} \sum_{i=1}^{N} w_{is}(t) = \frac{N_{\text{pos}}(t)}{N} \frac{\sum_{i=1}^{N} w_{is}(t)}{N_{\text{pos}}(t)} = P_{\text{overall}}(t) C_s(t) W_{Ds}(t)$$

where $w_{is} \geq 0$ is the contribution of child $i$ to the prevalence of serotype $s$. $N_{\text{pos}}(t)$ is the number of pneumococcal carriers under survey round $t$. $P_{\text{overall}}(t)$ is the marginal prevalence of overall pneumococcal carriage, and $C_s(t)$ is population-standardised serotype composition under the corresponding allocation approach. $W_{Ds}(t)$ is a serotype-specific density reweighting factor capturing how predicted total pneumococcal density redistributes that composition across the population.

For the serotype-specific density approach, serotype-specific prevalence was estimated using the full model above. Observed total pneumococcal density contributed to the sample-level weights used to estimate serotype composition among carriers. The fitted density model was then used to marginalise this composition over the population distribution of covariates and carriage multiplicity. For the dominant serotype, equal share, and relative abundance approaches, pneumococcal density was not included, so that $W_{Ds}(t) \equiv 1$ and

$$P_s(t) = P_{\text{overall}}(t) C_s(t)$$

##### *Overall carriage prevalence*

Overall pneumococcal carriage prevalence was estimated among all children using Bayesian logistic regression. Let $Z_i$ denote the carriage status of child $i$, where $Z_i = 1$ if pneumococcus was detected and $Z_i = 0$ otherwise. We assumed

$$Z_i \sim \text{Bernoulli}(\psi_i)$$

with

$$\text{logit}(\psi_i) = \alpha_{t(i)} + x_i^{\text{car}\top} \beta^{\text{car}}$$

where $\psi_i$ is the probability of pneumococcal carriage, $\alpha_{t(i)}$ is the survey-specific intercept. $x_i^{\text{car}}$ is the vector of prespecified adjustment covariates, and $\beta^{\text{car}}$ is the corresponding vector of regression coefficients.

Survey-specific marginal overall carriage prevalence was obtained by posterior standardisation over the empirical covariate distribution of the analysis population:

$$P_{\text{overall}}(t) = \frac{1}{N} \sum_{i=1}^{N} \psi_i(t)$$

where $\psi_i(t)$ is the posterior-predicted probability of carriage for child $i$ under survey round $t$, evaluated over the empirical covariate distribution of the analysis population.

##### *Serotype composition among carriers*

Among carriers, serotype-specific contributions were modelled using Bayesian fractional multinomial-logit regression. For all four approaches, the posterior-predicted contribution of serotype s for child $i$ under survey round $t$ was modelled as

$$\rho_{is}(t) = \frac{\exp\{\alpha_{s,t}^{\text{comp}} + \mathbf{x}_i^{\text{comp}}(t)^\top \boldsymbol{\beta}_s^{\text{comp}}\}}{\sum_{r=1}^{K} \exp\{\alpha_{r,t}^{\text{comp}} + \mathbf{x}_i^{\text{comp}}(t)^\top \boldsymbol{\beta}_r^{\text{comp}}\}}, s = 1, \ldots, K$$

where $K$ is the number of serotype categories, $\rho_{is}(t)$ is the predicted serotype composition among carriers, $\alpha_{s,t}^{\text{comp}}$ is the survey-specific intercept for serotype $s$, $x_i^{\text{comp}}(t)$ is the design vector for the composition model under survey round $t$, and $\beta_s^{\text{comp}}$ is the serotype-specific vector of regression coefficients.

The approaches differed in the sample-level contributions entering the common fractional multinomial log-likelihood

$$\mathcal{L} = \sum_{i:Z_i=1} \sum_{s=1}^{K} w_{is} \log \rho_{is}(t)$$

The serotype-specific density approach was

$$\mathcal{L} = \sum_{i:Z_i=1} \sum_{s=1}^{K} w_{is} \log \rho_{is}(t) = \sum_{i:Z_i=1} \frac{\Theta_{\text{i}}}{\overline{\Theta}} \sum_{s=1}^{K} \theta_{is} \log \rho_{is}(t)$$

Here, $\overline{\Theta}$ is the arithmetic mean total pneumococcal density among carriers in the corresponding survey round. The model-based serotype composition among carriers was then obtained by carriage-probability-weighted standardisation:

$$C_s(t) = \frac{\sum_{i=1}^{N} \psi_i(t)\, \rho_{is}(t)}{\sum_{i=1}^{N} \psi_i(t)}$$

##### ***Density model among carriers***

Among carriers, total pneumococcal density was modelled on the natural-log scale using a lognormal regression model. We assumed

$$\log(\Theta_i) \sim \text{Normal}(\mu_i, \sigma^2)$$

with

$$\mu_i(t, n_i) = x_i^{\text{dens}}(t)^\top \beta^{\text{dens}} + \gamma_2\, I(n_i \geq 2) + \gamma_3\, I(n_i \geq 3)$$

where $\Theta_{\text{i}}$ denotes total pneumococcal density for sample $i$, $n_i \in \{1,2,3\}$ denotes the number of detected serotypes, $x_i^{\text{dens}}(t)$ is the design vector for the density model, $\beta^{\text{dens}}$ is the corresponding vector of regression coefficients (survey-specific intercepts and covariate coefficients; Table S2), and $I(n_i \geq 2)$ and $I(n_i \geq 3)$ indicate carriage involving at least two and at least three detected serotypes, respectively.

Because carriage multiplicity was included as a predictor of density, expected density under each counterfactual survey round was obtained by marginalising over the corresponding predicted distribution of carriage multiplicity among carriers. We modelled multiplicity $n_i$ as

$$n_i \sim Categorical\{\pi_i(t)\}$$

with

$$\pi_{ig}(t) = P\{n_i = g \mid Z_i = 1, t, \boldsymbol{x}_i\}, \qquad g = 1,2,3$$

The predicted total density for child $i$ under survey round $t$ was then

$$\hat{\Theta}_i(t) = \sum_{g=1}^{3} \pi_{ig}\,(t) exp\left\{ \boldsymbol{x}_i^{dens}(t)^\top \beta^{dens} + \gamma_2 I(g \geq 2) + \gamma_3 I(g \geq 3) + \frac{\sigma^2}{2} \right\}$$

##### ***Density reweighting and serotype-specific prevalence***

Using the posterior-predicted serotype composition $\rho_{is}(t)$, the proportion of total predicted pneumococcal density attributable to serotype $s$ was defined as:

$$Prop_{Ds}(t) = \frac{\sum_{i=1}^{N} \psi_i(t)\widehat{\Theta}_i(t)\rho_{is}(t)}{\sum_{i=1}^{N} \psi_i(t)\widehat{\Theta}_i(t)}$$

The corresponding serotype-specific density reweighting factor was defined as the ratio of this density-weighted share to the carriage-probability-weighted share of the same fitted composition:

$$W_{Ds}(t) = \frac{Prop_{Ds}(t)}{C_s(t)} = \left. \frac{\sum_{i=1}^{N} \psi_i(t)\widehat{\Theta}_i(t)\rho_{is}(t)}{\sum_{i=1}^{N} \psi_i(t)\widehat{\Theta}_i(t)} \middle/ \frac{\sum_{i=1}^{N} \psi_i(t)\,\rho_{is}(t)}{\sum_{i=1}^{N} \psi_i(t)} \right.$$

Thus, serotype-specific prevalence under the serotype-specific density approach was estimated as

$$P_s(t) = \frac{1}{N}\sum_{i=1}^{N} w_{is}(t) = P_{\text{overall}}(t)C_s(t)W_{Ds}(t) = P_{\text{overall}}(t) \times C_s(t) \times \frac{Prop_{Ds}(t)}{C_s(t)}$$

$$= \left(\frac{1}{N}\sum_{i=1}^{N} \psi_i(t)\right)\left(\frac{\sum_{i=1}^{N} \psi_i(t)\widehat{\Theta}_i(t)\rho_{is}(t)}{\sum_{i=1}^{N} \psi_i(t)\widehat{\Theta}_i(t)}\right)$$

For the dominant serotype, equal share, and relative abundance approaches, serotype-specific prevalence was derived from the full model and $W_{Ds}(t) \equiv 1$:

$$P_s(t) = P_{\text{overall}}(t) \times C_s(t) = \left(\frac{1}{N}\sum_{i=1}^{N} \psi_i(t)\right)\left(\frac{\sum_{i=1}^{N} \psi_i(t)\rho_{is}(t)}{\sum_{i=1}^{N} \psi_i(t)}\right)$$

##### ***PCV10 serotype, non-PCV10 serotype carriage prevalence and prevalence ratios***

The prevalences of PCV10 serotype carriage and non-PCV10 serotype carriage were calculated by summing serotype-specific prevalences over the corresponding serotype set:

$$P_{VT}(t) = \sum_{s \in VT} P_s(t),\ P_{NVT}(t) = \sum_{s \in NVT} P_s(t)$$

where VT denotes the PCV10 serotypes 1, 4, 5, 6B, 7F, 9V, 14, 18C, 19F, and 23F, and NVT denotes all other serotypes, including non-encapsulated pneumococci.

For each post-PCV10 survey round $t$, prevalence ratios were calculated relative to the October 2016 baseline survey $t_0$:

$$PR_A(t) = \frac{P_A(t)}{P_A(t_0)}$$

where $A$ denotes an individual serotype, PCV10 serotype carriage, or non-PCV10 serotype carriage.

##### ***Adjustment and posterior summaries***

Unadjusted models included only the carriage data. Adjusted models additionally included age, maternal education, household income, household size, regular contact with children aged <5 years, trial arm, and severe chronic illness (presence of any severe chronic, non-congenital illness or medical condition). These covariates were selected a priori using a directed acyclic graph (Figure S1) based on previously reported confounders for carriage.

Overall and multiple serotype carriage prevalence by carriage state were estimated using a Bayesian multinomial-logit model in which each child was classified by the number of detected serotypes (none, one, two, or three); multiple serotype carriage was defined as detection of at least two pneumococcal serotypes. Among children with multiple serotype carriage, the proportions of PCV10-only, non-PCV10-only, mixed PCV10-dominant, and mixed non-PCV10-dominant carriage were estimated using a second multinomial-logit model. Survey-specific marginal prevalences, proportions, and their ratios relative to October 2016 were obtained using the same posterior-standardisation approach as for overall pneumococcal carriage. We additionally applied the unified Bayesian framework described above to children with multiple serotype carriage to estimate serotype-specific carriage proportion and corresponding proportion ratios relative to October 2016. For each posterior draw, counterfactual predictions were generated for each child under each survey round while retaining the observed covariate distribution of the analysis population. These predictions were averaged over children within each draw to obtain survey-specific marginal prevalences or proportions, and ratios relative to October 2016 were formed within the same draw. All estimates are reported as posterior medians with 95% credible intervals (95% CrI), calculated as the 2.5th and 97.5th percentiles across posterior draws.

Bayesian models were fitted in R version 4.5.2 using Stan through the cmdstanr package and the R package pneumoalloc (version 0.1.0). Four Markov chain Monte Carlo chains were run for 3000 iterations each, including 1000 warm-up iterations. Convergence and sampling adequacy were assessed using R-hat, bulk effective sample size (bulk-ESS), and tail effective sample size (tail-ESS). Sampling diagnostics were considered adequate when all monitored parameters had $\hat{R} < 1.01$, and both bulk-ESS and tail-ESS exceeded 100 per chain.[4] We additionally examined divergent transitions, maximum treedepth warnings, energy Bayesian fraction of missing information and trace plots, and compared posterior estimates from the unadjusted models with the corresponding crude survey-specific proportions. No material sampling or model-fit problems were identified.

##### *Prior specification*

Weakly informative prior distributions were specified to provide regularisation while allowing the likelihood to dominate posterior estimation. Priors were selected according to the scale and interpretation of each parameter and are summarised in Table S2.

#### Sensitivity analyses

##### *Presence-based approach*

As a sensitivity analysis, carriage outcomes were recalculated using a presence-based definition that has been used in pneumococcal carriage and vaccine impact studies.[5-7] Unlike the four allocation approaches, overall pneumococcal, PCV10 serotype, non-PCV10 serotype, and individual serotype carriage were defined independently as child-level binary outcomes. Overall pneumococcal carriage was defined as detection of at least one pneumococcal serotype, PCV10 serotype carriage as detection of at least one PCV10 serotype, non-PCV10 serotype carriage as detection of at least one non-PCV10 serotype, multiple serotype carriage as detection of at least two serotypes, and individual serotype carriage as detection of the corresponding serotype, irrespective of dominance, relative abundance, or serotype-specific density. Thus, a child carrying both a PCV10 and a non-PCV10 serotype was considered positive for both group-specific outcomes, and a child carrying multiple individual serotypes was considered positive for each detected serotype. Consequently, PCV10 serotype and non-PCV10 serotype carriage prevalences were not constrained to sum to overall pneumococcal carriage prevalence.

##### *Illustrative simulations in high carriage, high multiple serotype carriage settings*

###### *Simulation 1: empirical-resampling scenario*

Multiple serotype carriage was relatively uncommon in the observed Nha Trang surveys, potentially limiting differences among approaches for allocating dominant and minority serotypes. We therefore constructed an illustrative high-carriage scenario to assess the four allocation approaches and presence-based approach in a population with more frequent multiple serotype carriage. For each of October 2016 and October 2019, we generated a simulated population of 1,000 children. To represent a high-carriage, high multiple serotype carriage setting, informed by published high-carriage populations,[8-10] overall pneumococcal carriage prevalence was fixed at 70%, corresponding to 300 non-carriers and 700 carriers. Among carriers, 50% had multiple serotype carriage. Of those with multiple serotype carriage, 70% carried two serotypes and 30% carried three. The simulated population therefore comprised 350 children with single-serotype carriage, 245 with two-serotype carriage, and 105 with three-serotype carriage. For each survey period, non-carriers and children with single- or two-serotype carriage were sampled with replacement from the corresponding carriage groups observed in the October 2016 or October 2019 Nha Trang data. This preserved the period-specific distributions of detected serotypes, microarray-derived relative abundance, total pneumococcal density, and adjustment covariates within these carriage groups. Because observed three-serotype carriage was sparse, synthetic three-serotype profiles were generated using empirical information on serotype composition, relative abundance, and density from the observed carriage data. The resulting October 2016 and October 2019 populations were analysed using the same four allocation approaches, the presence-based approach, Bayesian framework, and adjustment variables as in the primary analysis.

##### *Simulation 2: structured minority-replacement scenario*

To examine a setting in which allocation of minority serotypes was expected to have a greater influence on estimated replacement, we constructed a second synthetic high-carriage population. The population size, overall carriage prevalence, frequency of multiple serotype carriage, and distribution of two- and three-serotype carriage were kept consistent with the first simulation. Unlike the empirical-resampling scenario, serotype composition was deliberately generated so that PCV10 serotypes predominated before vaccine introduction, whereas after introduction non-PCV10 replacement occurred preferentially in minority positions within multiple serotype carriage. The simulated datasets were analysed using the same four allocation approaches, presence-based approach, Bayesian models, and adjustment strategy as the primary analysis.

#### Interaction between carriage multiplicity and pneumococcal density

Based on the described density model among carriers, we examined whether the association between carriage multiplicity and total pneumococcal density varied across survey rounds. We fitted an extended lognormal regression model:

$$\log(\Theta_i) \sim \text{Normal}(\mu_i, \sigma^2)$$

$$\mu_i(t, n_i) = x_i^{\text{dens}}(t)^\top \beta^{\text{dens}} + \gamma_{2t_i} \, I(n_i \geq 2) + \gamma_{3t_i} \, I(n_i \geq 3)$$

where $t_i$ denotes the survey round for child $i$. Within survey $t$, $\exp(\gamma_{2,t})$, $\exp(\gamma_{3,t})$, and $\exp(\gamma_{2,t} + \gamma_{3,t})$ represent the density ratios for two versus one, three versus two, and three versus one serotype, respectively. The model was adjusted for the same prespecified covariates as the primary density model.

**Table S1. Hypothetical worked example illustrating four approaches for allocating serotype-specific carriage contributions and the presence-based approach in a population of 10 children.**

| ID | Detected serotype | Serotype group | Number of serotypes, $n_i$ | Relative abundance, $\theta_{is}$ | Total density, $\Theta_i$, $10^5$ GE/mL | Serotype-specific density, $\theta_{is}\Theta_i$ | Dominant serotype | Equal share | Relative abundance | Serotype-specific density | Presence-based |
|---|---|---|---|---|---|---|---|---|---|---|---|
| 1 | 6B | PCV10 | 1 | 1.00 | 1.0 | 1.0 | 1 | 1.000 | 1.000 | 1.000 | 1 |
| 2 | 19F | PCV10 | 1 | 1.00 | 1.0 | 1.0 | 1 | 1.000 | 1.000 | 1.000 | 1 |
| 3 | 15A | Non-PCV10 | 1 | 1.00 | 1.0 | 1.0 | 1 | 1.000 | 1.000 | 1.000 | 1 |
| 4 | 6B | PCV10 | 2 | 0.70 | 2.0 | 1.4 | 1 | 0.500 | 0.700 | 1.400 | 1 |
| 4 | 15A | Non-PCV10 | 2 | 0.30 | 2.0 | 0.6 | 0 | 0.500 | 0.300 | 0.600 | 1 |
| 5 | 19F | PCV10 | 2 | 0.60 | 0.5 | 0.3 | 1 | 0.500 | 0.600 | 0.300 | 1 |
| 5 | 23A | Non-PCV10 | 2 | 0.40 | 0.5 | 0.2 | 0 | 0.500 | 0.400 | 0.200 | 1 |
| 6 | 6B | PCV10 | 3 | 0.50 | 0.5 | 0.25 | 1 | 0.333 | 0.500 | 0.250 | 1 |
| 6 | 15A | Non-PCV10 | 3 | 0.30 | 0.5 | 0.15 | 0 | 0.333 | 0.300 | 0.150 | 1 |
| 6 | 23A | Non-PCV10 | 3 | 0.20 | 0.5 | 0.1 | 0 | 0.333 | 0.200 | 0.100 | 1 |
| 7-10 | None | - | 0 | 0 | 0 | 0 | 0 | 0 | 0 | 0 | 0 |
| | PCV10 serotypes | - | - | - | - | - | 5 | 3.333 | 3.800 | 3.950 | 5 |
| | Non-PCV10 serotypes | - | - | - | - | - | 1 | 2.667 | 2.200 | 2.050 | 4 |
| | Overall carriage | - | - | - | - | - | 6 | 6 | 6 | 6 | 6 |

Note: values are hypothetical. Relative abundances sum to 1 within each carriage-positive sample. Under the dominant serotype approach, only the serotype with the highest relative abundance receives a weight of 1 and ignores all other minority serotypes. Under the equal share approach, each detected serotype receives a weight of $1/n_i$, where $n_i$ is the number of serotypes detected in sample $i$. Under the relative abundance approach, the weight equals the microarray-derived relative abundance. Under the serotype-specific density approach, the weight is calculated as $\Theta_i\theta_{is}/\bar{\Theta}$, where $\Theta_i$ is total pneumococcal density in sample $i$, $\theta_{is}$ is the relative abundance of serotype $s$, and $\bar{\Theta}$ is the mean total density among carriage-positive samples. In this example, $\bar{\Theta} = 1.0 \times 10^5$ GE/mL. Under the presence-based approach, each detected serotype is assigned a value of 1 irrespective of dominance, relative abundance, or density. PCV10 and non-PCV10 carriage are defined independently at the child level as detection of at least one serotype in the respective group. Thus, a child carrying both PCV10 and non-PCV10 serotypes contributes to both group-specific outcomes. The four allocation approaches produce the same overall carriage prevalence of 60%, while producing different PCV10, non-PCV10, and individual-serotype prevalence estimates. Overall carriage prevalence is also 60% under the presence-based approach, although PCV10 and non-PCV10 prevalences are not constrained to sum to overall carriage prevalence.

**Table S2. Prior distributions for model parameters.**

| Model parameter | Description | Prior distribution* |
|---|---|---|
| ***Overall carriage model (unified Bayesian framework)*** | | |
| $\alpha_t$ | Survey-specific intercepts (log odds) | $N(0, 2.5)$ |
| $\beta^{\text{car}}$ | Covariate coefficients (log odds) | $N(0, 2.5)$ |
| ***Serotype composition among carriers (unified Bayesian framework)†*** | | |
| $\alpha_{s,t}^{\text{comp}}$ | Survey-specific intercepts for serotype $s$ (log share ratio) | $N(0, 2)$ |
| $\beta_s^{\text{comp}}$ | Covariate coefficients for serotype $s$ (log share ratio) | $N(0, 2)$ |
| ***Carriage multiplicity among carriers (unified Bayesian framework)†*** | | |
| Coefficients for $\pi_{ig}(t)$ | Survey-specific intercepts and covariate coefficients for $g = 2, 3$ detected serotypes (log odds) | $N(0, 2)$ |
| ***Pneumococcal density among carriers (unified Bayesian framework)*** | | |
| $\beta^{\text{dens}}$ | Survey-specific intercepts (natural-log GE per mL) | $N(\ln 10^6, 3)$ |
| $\beta^{\text{dens}}$ | Covariate coefficients (log density ratio) | $N(0, 1)$ |
| $\gamma_2, \gamma_3$ | Additional log density for carriage of at least two and at least three detected serotypes | $N(0, 1)$ |
| $\sigma$ | Residual standard deviation (natural-log density scale) | $\text{Exponential}(0.5)$ |
| ***Overall and multiple serotype carriage model†*** | | |
| $\alpha_{tn}$ | Survey-specific intercepts for carriage states $n = 1, 2, 3$ (log odds) | $N(0, 2.5)$ |
| $\beta_n$ | Covariate coefficients for carriage states $n = 1, 2, 3$ (log odds) | $N(0, 2.5)$ |
| ***Composition of multiple serotype carriage model†*** | | |
| Intercepts and coefficients | Survey-specific intercepts and covariate coefficients for each non-reference composition category (log odds) | $N(0, 2)$ |

*Normal priors are parameterised by mean and standard deviation, and the exponential prior by its rate.

†Coefficients of the reference category were fixed at 0: the pooled category of other non-PCV10 serotypes for serotype composition among carriers; single-serotype carriage ($g = 1$) for carriage multiplicity among carriers; no carriage ($n = 0$) for the overall and multiple serotype carriage model; and mixed non-PCV10-dominant carriage for the composition of multiple serotype carriage model.

**Table S3. Pneumococcal carriage prevalence for overall and multiple serotype carriage among all children, composition among children with multiple serotype carriage, and carriage density among carriers in October 2016.**

| | |
|---|---|
| **Pneumococcal carriage prevalence among all children, % (95% CrI)** | |
| Overall carriage | 29.2 (27.5-30.9) |
| Multiple serotype carriage | 4.3 (3.6-5.1) |
| **Composition among children with multiple serotype carriage, % (95% CrI)** | |
| PCV10-only | 11.8 (6.9-18.5) |
| Non-PCV10-only | 34.1 (25.9-42.8) |
| Mixed PCV10-dominant* | 31.4 (23.6-40.2) |
| Mixed non-PCV10-dominant* | 22.1 (15.6-29.9) |
| **Pneumococcal density among carriers (median, IQR, $\log_{10}$ GE per mL)** | |
| Overall | 5.87 (4.81-6.69) |
| PCV10 serotype | 5.85 (4.82-6.72) |
| Non-PCV10 serotype | 5.77 (4.76-6.59) |
| Carrying one serotype | 5.81 (4.70-6.67) |
| Multiple serotype carriage | 6.17 (5.35-6.81) |
| Carrying two serotypes | 6.22 (5.41-6.83) |
| Carrying three serotypes | 5.89 (5.16-6.30) |

* Mixed carriage contains both PCV10 and non-PCV10 serotypes; dominance is defined by the serotype with the highest microarray-derived relative abundance.

**Table S4. Pneumococcal carriage prevalence for PCV10 serotypes, non-PCV10 serotypes and individual serotypes among all children across four approaches in October 2016.**

| Serotype | Dominant serotype approach | Equal share approach | Relative abundance approach | Serotype-specific density approach |
| --- | --- | --- | --- | --- |
| **PCV10 serotypes** | 13.8 (12.6-15.1) | 13.6 (12.4-15.0) | 13.8 (12.6-15.1) | 12.7 (11.5-13.9) |
| 1 | 0.0 (0.0-0.2) | 0.0 (0.0-0.2) | 0.0 (0.0-0.2) | 0.0 (0.0-0.1) |
| 6B | 4.2 (3.5-5.0) | 4.0 (3.3-4.8) | 4.1 (3.5-4.9) | 3.8 (3.2-4.6) |
| 9V | 0.0 (0.0-0.2) | 0.0 (0.0-0.2) | 0.0 (0.0-0.2) | 0.0 (0.0-0.1) |
| 14 | 0.8 (0.5-1.2) | 0.8 (0.5-1.2) | 0.8 (0.5-1.2) | 0.6 (0.3-0.9) |
| 19F | 5.7 (4.8-6.6) | 5.7 (4.9-6.7) | 5.7 (4.9-6.6) | 5.8 (5.0-6.7) |
| 23F | 3.0 (2.4-3.6) | 2.9 (2.4-3.6) | 3.0 (2.4-3.7) | 2.4 (1.9-3.0) |
| **Non-PCV10 serotypes** | 15.3 (14.0-16.7) | 15.5 (14.2-16.9) | 15.4 (14.1-16.7) | 16.5 (15.2-17.9) |
| 6A | 9.3 (8.3-10.4) | 9.0 (7.9-10.1) | 9.2 (8.1-10.3) | 13.2 (12.0-14.5) |
| 11A | 0.2 (0.1-0.5) | 0.2 (0.1-0.4) | 0.2 (0.1-0.5) | 0.0 (0.0-0.1) |
| 15A | 0.6 (0.3-0.9) | 0.6 (0.3-0.9) | 0.6 (0.3-0.9) | 0.3 (0.1-0.5) |
| 15B/C | 0.5 (0.3-0.8) | 0.5 (0.3-0.8) | 0.5 (0.3-0.8) | 0.4 (0.2-0.6) |
| 19A | 0.5 (0.3-0.8) | 0.4 (0.2-0.7) | 0.5 (0.3-0.8) | 0.6 (0.4-0.9) |
| 23A | 0.1 (0.0-0.3) | 0.1 (0.0-0.3) | 0.1 (0.0-0.3) | 0.0 (0.0-0.1) |
| 34 | 0.2 (0.1-0.5) | 0.2 (0.1-0.5) | 0.2 (0.1-0.5) | 0.1 (0.0-0.3) |
| 35B | 0.2 (0.1-0.4) | 0.2 (0.1-0.4) | 0.2 (0.1-0.4) | 0.2 (0.1-0.3) |
| NT2 | 3.1 (2.5-3.8) | 3.7 (3.0-4.4) | 3.3 (2.7-4.0) | 1.5 (1.1-2.0) |
| Other NVT | 0.4 (0.2-0.7) | 0.5 (0.3-0.7) | 0.4 (0.2-0.7) | 0.2 (0.1-0.3) |

**Table S5. Pneumococcal carriage proportion for PCV10 serotypes, non-PCV10 serotypes and individual serotypes among children with multiple serotype carriage across four approaches in October 2016.**

| Serotype | Dominant serotype approach | Equal share approach | Relative abundance approach | Serotype-specific density approach |
| --- | --- | --- | --- | --- |
| **PCV10 serotypes** | 42.4 (33.9-51.2) | 37.5 (29.0-46.4) | 41.2 (32.6-49.9) | 41.8 (33.4-50.6) |
| 6B | 12.2 (7.4-18.7) | 6.7 (3.1-12.1) | 10.0 (5.5-16.1) | 8.9 (4.6-14.9) |
| 14 | 3.1 (1.0-7.1) | 2.9 (0.9-6.7) | 2.8 (0.8-6.8) | 1.0 (0.1-3.9) |
| 19F | 19.1 (12.7-26.6) | 20.3 (13.7-28.4) | 20.3 (13.8-27.9) | 27.4 (20.1-35.8) |
| 23F | 7.2 (3.5-12.7) | 6.8 (3.2-12.2) | 7.3 (3.6-12.8) | 3.6 (1.3-7.9) |
| **Non-PCV10 serotypes** | 57.6 (48.8-66.1) | 62.5 (53.6-71.0) | 58.8 (50.1-67.4) | 58.2 (49.4-66.6) |
| 6A | 29.2 (21.6-37.9) | 21.6 (14.8-29.6) | 25.6 (18.2-33.8) | 25.9 (18.6-34.2) |
| 11A | 0.8 (0.1-3.3) | 0.5 (0.0-2.7) | 0.8 (0.1-3.2) | 0.2 (0.0-1.7) |
| 15A | 1.5 (0.3-4.6) | 1.6 (0.3-4.7) | 1.2 (0.2-4.0) | 2.3 (0.6-5.9) |
| 15B/C | 2.3 (0.6-5.8) | 1.5 (0.3-4.6) | 2.0 (0.5-5.6) | 0.3 (0.0-2.0) |
| 19A | 0.8 (0.1-3.3) | 0.5 (0.0-2.6) | 0.8 (0.1-3.3) | 0.6 (0.1-2.8) |
| 23A | 0.8 (0.1-3.3) | 0.5 (0.0-2.6) | 0.8 (0.1-3.3) | 0.2 (0.0-1.8) |
| 34 | 1.5 (0.3-4.7) | 1.2 (0.2-4.0) | 1.4 (0.3-4.5) | 0.8 (0.1-3.2) |
| 35B | 0.8 (0.1-3.3) | 0.5 (0.0-2.6) | 0.6 (0.1-2.7) | 0.2 (0.0-1.8) |
| NT2 | 15.5 (9.8-22.8) | 30.0 (22.1-39.0) | 21.4 (14.8-29.6) | 24.5 (17.5-32.9) |
| Other NVT | 2.0 (0.8-4.3) | 2.3 (1.0-4.8) | 2.1 (0.9-4.5) | 1.2 (0.4-3.0) |

**Table S6. Unadjusted (PR) and adjusted (aPR) prevalence ratios for overall and multiple serotype carriage for each post-PCV10 survey compared with the October 2016 survey.**

| | June 2017 | | Nov. 2017 | | Oct. 2018 | | Oct. 2019 | | Oct. 2020 | | July 2022 | |
|---|---|---|---|---|---|---|---|---|---|---|---|---|
| | PR (95% CrI) | aPR* (95% CrI) | PR (95% CrI) | aPR* (95% CrI) | PR (95% CrI) | aPR* (95% CrI) | PR (95% CrI) | aPR* (95% CrI) | PR (95% CrI) | aPR* (95% CrI) | PR (95% CrI) | aPR* (95% CrI) |
| Overall carriage | 1.04 (0.96-1.13) | 1.02 (0.94-1.10) | 1.14 (1.06-1.24) | 1.14 (1.05-1.23) | 0.98 (0.90-1.06) | 0.97 (0.89-1.05) | 0.99 (0.91-1.07) | 0.97 (0.89-1.05) | 0.75 (0.68-0.82) | 0.72 (0.65-0.79) | 0.78 (0.71-0.86) | 0.75 (0.68-0.83) |
| Multiple serotype carriage | 0.90 (0.70-1.16) | 0.87 (0.68-1.14) | 1.17 (0.92-1.49) | 1.17 (0.91-1.49) | 0.71 (0.54-0.94) | 0.72 (0.54-0.95) | 0.66 (0.50-0.88) | 0.66 (0.49-0.87) | 0.50 (0.36-0.67) | 0.47 (0.34-0.64) | 0.43 (0.30-0.59) | 0.42 (0.29-0.59) |

*Adjusted for age, maternal education, household income, household size, regular contact with children aged <5 years, trial arm, and severe chronic illness (presence of any severe chronic, non-congenital illness or medical condition).

**Table S7. Unadjusted and adjusted proportion ratios for serotype composition among children with multiple serotype carriage for each post-PCV10 survey compared with the October 2016 survey.**

| Category | Group | June 2017 | Nov. 2017 | Oct. 2018 | Oct. 2019 | Oct. 2020 | July 2022 |
|---|---|---|---|---|---|---|---|
| PCV10-only | Unadjusted proportion ratio (95% CrI) | 0.46 (0.17-1.12) | 0.14 (0.03-0.44) | 0.06 (<0.01-0.34) | 0.06 (<0.01-0.32) | 0.05 (<0.01-0.37) | 0.03 (<0.01-0.34) |
| Non-PCV10-only | Unadjusted proportion ratio (95% CrI) | 1.63 (1.21-2.22) | 1.99 (1.54-2.66) | 2.12 (1.61-2.84) | 2.41 (1.87-3.23) | 2.53 (1.96-3.38) | 2.85 (2.26-3.75) |
| Mixed PCV10-dominant* | Unadjusted proportion ratio (95% CrI) | 0.64 (0.40-1.00) | 0.49 (0.30-0.77) | 0.37 (0.19-0.67) | 0.16 (0.05-0.39) | 0.26 (0.09-0.57) | 0.01 (<0.01-0.12) |
| Mixed non-PCV10-dominant* | Unadjusted proportion ratio (95% CrI) | 0.83 (0.49-1.37) | 0.66 (0.39-1.10) | 0.66 (0.36-1.16) | 0.50 (0.23-0.95) | 0.18 (0.05-0.50) | 0.04 (<0.01-0.25) |
| PCV10-only | Adjusted proportion ratio (95% CrI)[†] | 0.52 (0.20-1.22) | 0.15 (0.03-0.48) | 0.06 (<0.01-0.42) | 0.05 (<0.01-0.34) | 0.05 (<0.01-0.49) | 0.02 (<0.01-0.32) |
| Non-PCV10-only | Adjusted proportion ratio (95% CrI)[†] | 1.58 (1.18-2.14) | 1.96 (1.51-2.62) | 2.03 (1.55-2.76) | 2.35 (1.82-3.13) | 2.42 (1.87-3.24) | 2.78 (2.20-3.66) |
| Mixed PCV10-dominant* | Adjusted proportion ratio (95% CrI)[†] | 0.65 (0.41-1.02) | 0.47 (0.29-0.75) | 0.36 (0.18-0.63) | 0.16 (0.05-0.38) | 0.27 (0.10-0.59) | 0.01 (<0.01-0.12) |
| Mixed non-PCV10-dominant* | Adjusted proportion ratio (95% CrI)[†] | 0.81 (0.47-1.37) | 0.65 (0.38-1.09) | 0.72 (0.38-1.29) | 0.49 (0.23-0.95) | 0.20 (0.05-0.56) | 0.05 (<0.01-0.25) |

*Mixed carriage contains both PCV10 and non-PCV10 serotypes; dominance is defined by the serotype with the highest microarray-derived relative abundance.

[†]Adjusted for age, maternal education, household income, household size, regular contact with children aged <5 years, trial arm, and severe chronic illness (presence of any severe chronic, non-congenital illness or medical condition).

**Table S8. Unadjusted and adjusted median density ratios for all pneumococci, PCV10 serotype, and non-PCV10 serotype density among carriers in each post-PCV10 survey compared with the October 2016 survey.**

| | June 2017 | Nov. 2017 | Oct. 2018 | Oct. 2019 | Oct. 2020 | July 2022 |
|---|---|---|---|---|---|---|
| **All pneumococci** | | | | | | |
| Unadjusted median ratio (95% CrI) | 0.74 (0.56-0.98) | 1.82 (1.37-2.41) | 2.53 (1.91-3.39) | 1.22 (0.91-1.63) | 0.94 (0.68-1.28) | 3.39 (2.45-4.68) |
| Adjusted median ratio* (95% CrI) | 0.73 (0.55-0.97) | 1.80 (1.35-2.42) | 2.56 (1.90-3.42) | 1.19 (0.88-1.60) | 0.92 (0.67-1.28) | 3.35 (2.40-4.70) |
| **PCV10 serotypes** | | | | | | |
| Unadjusted median ratio (95% CrI) | 0.57 (0.36-0.89) | 1.02 (0.63-1.64) | 1.87 (1.08-3.20) | 0.71 (0.36-1.38) | 0.81 (0.37-1.78) | 3.53 (1.16-10.81) |
| Adjusted median ratio* (95% CrI) | 0.55 (0.35-0.88) | 0.97 (0.60-1.60) | 1.73 (0.98-3.06) | 0.66 (0.34-1.27) | 0.76 (0.35-1.64) | 3.32 (1.01-10.61) |
| **Non-PCV10 serotypes** | | | | | | |
| Unadjusted median ratio (95% CrI) | 0.90 (0.63-1.29) | 2.47 (1.74-3.49) | 3.07 (2.17-4.31) | 1.54 (1.09-2.17) | 1.11 (0.77-1.59) | 4.06 (2.80-5.85) |
| Adjusted median ratio* (95% CrI) | 0.91 (0.64-1.29) | 2.50 (1.76-3.56) | 3.18 (2.20-4.59) | 1.56 (1.10-2.24) | 1.13 (0.77-1.65) | 4.10 (2.79-6.00) |

*Adjusted for age, maternal education, household income, household size, regular contact with children aged <5 years, trial arm, and severe chronic illness (presence of any severe chronic, non-congenital illness or medical condition). Density ratios are reported on the original GE per mL scale.

**Table S9. Survey-specific unadjusted and adjusted pneumococcal density ratios, and ratios of density ratios relative to October 2016, comparing two-serotype with single-serotype carriage, three-serotype with single-serotype carriage, and three-serotype with two-serotype carriage among pneumococcal carriers, estimated using the survey-by-carriage multiplicity interaction model.**

| | Estimate | Oct. 2016 | June 2017 | Nov. 2017 | Oct. 2018 | Oct. 2019 | Oct. 2020 | July 2022 |
|---|---|---|---|---|---|---|---|---|
| **Density ratios** | | | | | | | | |
| Two versus single serotype | Unadjusted (95% CrI) | 2.41 (1.34-4.21) | 2.22 (1.27-3.83) | 2.95 (1.69-4.96) | 1.52 (0.83-2.81) | 2.12 (1.11-4.03) | 1.64 (0.77-3.48) | 2.64 (1.13-6.20) |
| Three versus single serotype | Unadjusted (95% CrI) | 1.42 (0.33-6.10) | 3.39 (0.66-16.95) | 2.16 (0.52-8.89) | 1.34 (0.23-8.02) | 1.52 (0.27-8.67) | 1.47 (0.20-10.47) | 1.21 (0.16-9.38) |
| Three versus two serotypes | Unadjusted (95% CrI) | 0.60 (0.14-2.53) | 1.52 (0.31-7.41) | 0.74 (0.18-3.05) | 0.87 (0.16-5.03) | 0.72 (0.14-3.82) | 0.89 (0.14-5.88) | 0.46 (0.07-2.88) |
| Two versus single serotype | Adjusted (95% CrI)* | 2.31 (1.32-4.03) | 2.18 (1.22-3.82) | 2.86 (1.66-4.82) | 1.50 (0.80-2.82) | 1.98 (1.03-3.83) | 1.55 (0.73-3.25) | 2.64 (1.14-6.32) |
| Three versus single serotype | Adjusted (95% CrI)* | 1.32 (0.30-5.67) | 3.25 (0.66-15.61) | 2.10 (0.52-8.46) | 1.29 (0.23-7.36) | 1.38 (0.25-7.50) | 1.39 (0.18-10.23) | 1.22 (0.16-9.59) |
| Three versus two serotypes | Adjusted (95% CrI)* | 0.57 (0.13-2.43) | 1.50 (0.32-7.12) | 0.73 (0.18-2.98) | 0.86 (0.17-4.66) | 0.71 (0.13-3.56) | 0.89 (0.14-5.79) | 0.47 (0.07-3.18) |
| **Ratio of density ratios** | | | | | | | | |
| Two versus single serotype | Unadjusted (95% CrI) | Reference | 0.93 (0.42-2.10) | 1.23 (0.55-2.73) | 0.64 (0.28-1.51) | 0.88 (0.37-2.10) | 0.69 (0.27-1.72) | 1.10 (0.39-3.10) |
| Three versus single serotype | Unadjusted (95% CrI) | Reference | 2.35 (0.27-20.89) | 1.53 (0.20-11.79) | 0.94 (0.10-9.23) | 1.07 (0.11-10.59) | 1.04 (0.09-11.75) | 0.85 (0.07-9.84) |
| Three versus two serotypes | Unadjusted (95% CrI) | Reference | 2.52 (0.29-22.30) | 1.24 (0.17-9.22) | 1.46 (0.16-13.94) | 1.20 (0.13-11.07) | 1.49 (0.15-15.65) | 0.77 (0.07-8.13) |
| Two versus single serotype | Adjusted (95% CrI)* | Reference | 0.94 (0.42-2.09) | 1.24 (0.57-2.64) | 0.65 (0.28-1.50) | 0.86 (0.36-2.01) | 0.67 (0.27-1.67) | 1.15 (0.41-3.18) |
| Three versus single serotype | Adjusted (95% CrI)* | Reference | 2.46 (0.27-21.77) | 1.61 (0.23-11.52) | 1.00 (0.10-9.07) | 1.05 (0.11-10.04) | 1.06 (0.09-13.07) | 0.96 (0.08-11.98) |
| Three versus two serotypes | Adjusted (95% CrI)* | Reference | 2.66 (0.31-23.62) | 1.31 (0.18-9.28) | 1.55 (0.17-13.77) | 1.24 (0.14-10.76) | 1.58 (0.16-16.65) | 0.83 (0.08-9.37) |

*Adjusted for age, maternal education, household income, household size, regular contact with children aged <5 years, trial arm, and severe chronic illness (presence of any severe chronic, non-congenital illness or medical condition).

**Table S10. Pneumococcal carriage prevalence among all children and overall density among carriers in each trial arm from October 2016 to July 2022.**

| Trial arm | Oct. 2016 | June 2017 | Nov. 2017 | Oct. 2018 | Oct. 2019 | Oct. 2020 | July 2022 |
|---|---|---|---|---|---|---|---|
| Overall pneumococcal carriage prevalence | | | | | | | |
| 0p+1 | 29.1 (25.8-32.5) | 28.8 (25.4-32.1) | 34.4 (31.0-37.9) | 32.3 (28.9-36.0) | 30.1 (26.7-33.6) | 24.4 (21.2-27.7) | 22.0 (18.8-25.5) |
| 1p+1 | 32.0 (28.6-35.5) | 34.6 (31.1-38.1) | 36.9 (33.2-40.6) | 25.6 (22.5-28.8) | 30.0 (26.8-33.4) | 20.1 (17.2-23.2) | 20.8 (17.6-24.2) |
| 2p+1 | 29.9 (26.4-33.3) | 32.1 (28.6-35.6) | 31.9 (28.5-35.5) | 30.3 (27.0-33.8) | 28.1 (24.8-31.6) | 24.5 (21.4-27.8) | 26.2 (23.0-29.6) |
| 3p+0 | 26.6 (23.3-30.0) | 27.2 (23.9-30.6) | 31.1 (27.5-34.8) | 26.6 (23.2-30.1) | 28.0 (24.5-31.6) | 18.8 (15.9-21.9) | 22.6 (19.0-26.3) |
| Multiple serotype carriage prevalence | | | | | | | |
| 0p+1 | 4.2 (2.8-5.8) | 3.3 (2.1-4.8) | 5.2 (3.8-7.0) | 4.3 (3.0-5.9) | 2.9 (1.9-4.3) | 2.6 (1.6-3.9) | 1.6 (0.8-2.8) |
| 1p+1 | 4.5 (3.1-6.2) | 4.7 (3.3-6.4) | 6.0 (4.4-7.9) | 2.7 (1.7-4.0) | 3.2 (2.0-4.6) | 1.8 (1.0-3.0) | 1.7 (0.9-3.0) |
| 2p+1 | 4.8 (3.4-6.6) | 4.5 (3.1-6.2) | 6.2 (4.6-8.2) | 3.0 (1.9-4.5) | 2.9 (1.8-4.3) | 2.7 (1.6-4.0) | 2.5 (1.5-3.9) |
| 3p+0 | 4.3 (2.9-5.9) | 3.5 (2.3-5.0) | 3.2 (2.0-4.7) | 2.8 (1.7-4.2) | 2.9 (1.8-4.4) | 2.1 (1.2-3.3) | 2.2 (1.2-3.6) |
| Overall pneumococcal density (median, IQR, $\log_{10}$ GE per mL) | | | | | | | |
| 0p+1 | 6.14 (4.99-6.81) | 5.44 (4.57-6.47) | 6.07 (5.10-6.93) | 6.43 (5.30-7.27) | 5.75 (4.83-6.63) | 5.97 (4.80-6.64) | 6.39 (5.20-7.31) |
| 1p+1 | 5.88 (4.72-6.69) | 5.89 (4.80-6.75) | 6.34 (5.29-7.12) | 6.07 (5.23-6.92) | 6.14 (4.92-6.83) | 5.76 (4.58-6.68) | 5.95 (5.13-6.96) |
| 2p+1 | 5.81 (4.82-6.58) | 5.76 (4.84-6.65) | 6.04 (5.12-6.86) | 6.22 (5.30-6.91) | 5.86 (5.00-6.75) | 5.93 (4.77-6.72) | 6.40 (5.52-7.58) |
| 3p+0 | 5.64 (4.70-6.68) | 5.56 (4.61-6.50) | 5.93 (4.93-6.92) | 6.24 (5.18-7.07) | 5.97 (4.99-6.84) | 5.77 (4.79-6.50) | 6.18 (5.38-7.46) |

Trial arms (PCV10 schedules): 0p+1, a single dose at age 12 months; 1p+1, doses at ages 2 and 12 months; 2p+1, doses at ages 2, 4, and 12 months; 3p+0, doses at ages 2, 3, and 4 months.

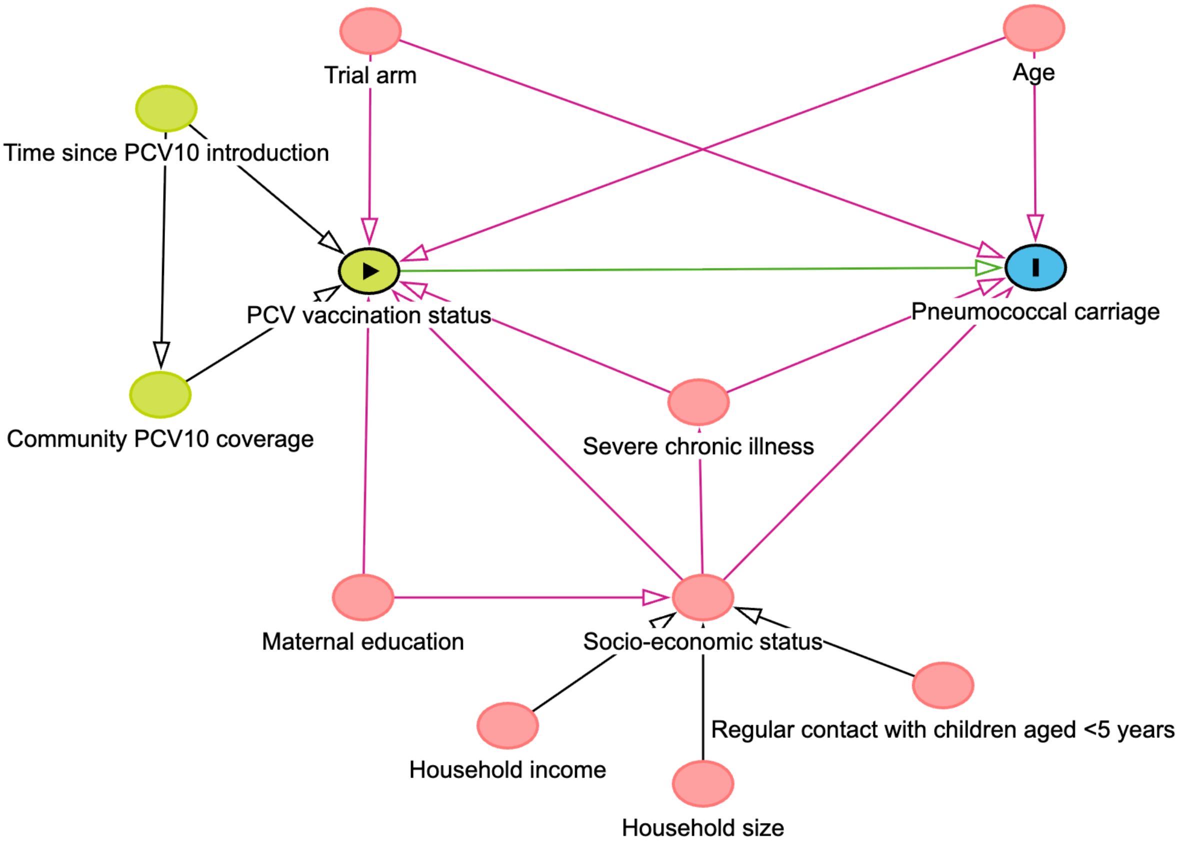


**Figure S1. Directed acyclic graph of the association between PCV10 vaccination status (exposure) and pneumococcal carriage (outcome).**

This directed acyclic graph (DAG) was specified a priori to assist with the identification of potential confounders. The green arrow denotes the causal pathway of interest, and pink arrows indicate potential biasing pathways. The blue node represents the outcome, the yellow nodes represent ancestors of the exposure, and the red nodes represent variables that may act as common causes of exposure and outcome. Based on this DAG, the adjustment set included age, maternal education, household income, household size, regular contact with children aged <5 years, trial arm, and severe chronic illness (presence of any severe chronic, non-congenital illness or medical condition).

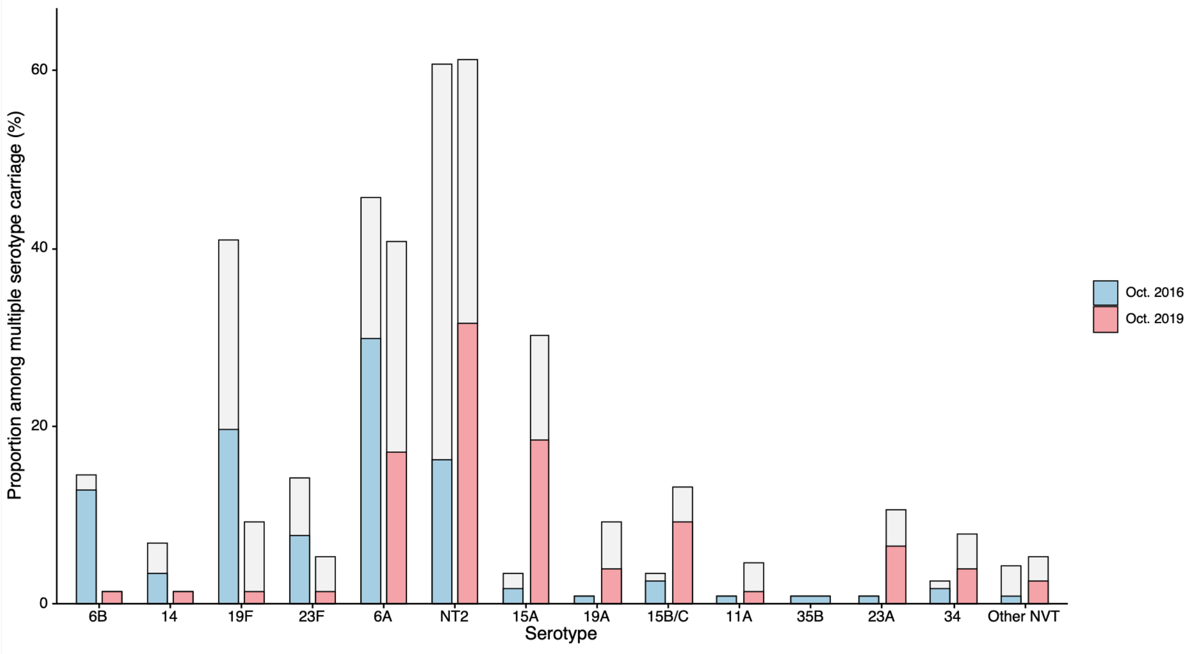


**Figure S2. Distribution of dominant and minority serotypes among children with multiple serotype carriage in October 2016 and October 2019.**

Solid bars represent carriage that was detected as a dominant serotype based on the within-sample microarray-derived relative abundance. Open bars represent carriage that was detected as a minority (second or third) serotype.

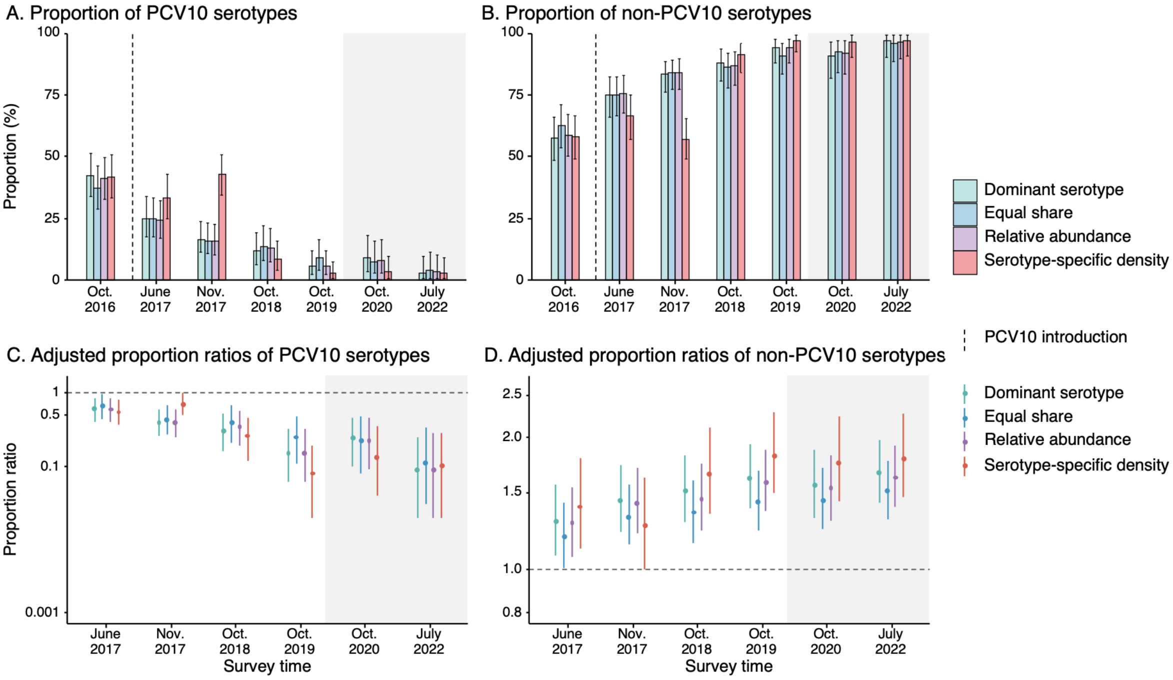


**Figure S3. PCV10 serotype carriage declined and non-PCV10 serotype carriage became predominant among children with multiple serotype carriage across allocation approaches.**

Proportion of serotype composition attributable to (A) PCV10 serotypes and (B) non-PCV10 serotypes from October 2016 to July 2022 among children aged 4-24 months with multiple serotype carriage. Estimates were obtained under four alternative approaches. Adjusted proportion ratios for (C) PCV10 serotypes and (D) non-PCV10 serotypes are shown for each post-PCV10 survey compared with the October 2016 baseline survey. The y-axes in panels C and D are displayed on a $\log_{10}$ scale. Bars and points represent posterior medians, and error bars represent 95% credible intervals. The vertical dashed line indicates PCV10 introduction, and the grey shaded region denotes the COVID-19 pandemic period.

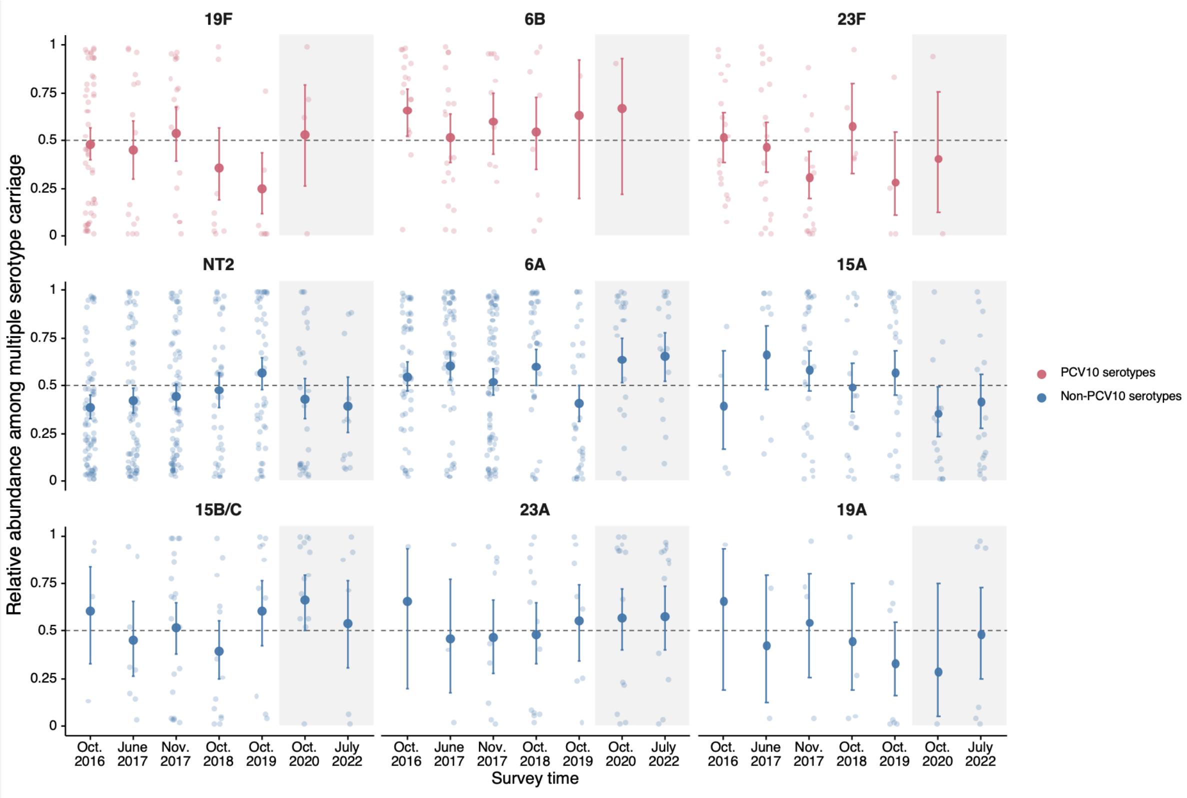


**Figure S4. Relative abundance of common serotypes varied over time among children with multiple serotype carriage but showed no consistent shift in within-host dominance.**

Relative abundance of common PCV10 and non-PCV10 serotypes among children aged 4-24 months with multiple serotype carriage across seven carriage surveys from October 2016 to July 2022. Small semi-transparent points represent individual samples with multiple serotype carriage, and larger filled points represent the mean relative abundance in each survey round. Error bars represent 95% credible intervals. The horizontal dashed line indicates 50% relative abundance; values above this line indicate within-sample dominance of the focal serotype. PCV10 serotypes are shown in red and non-PCV10 serotypes in blue. The grey shaded region denotes the COVID-19 pandemic period.

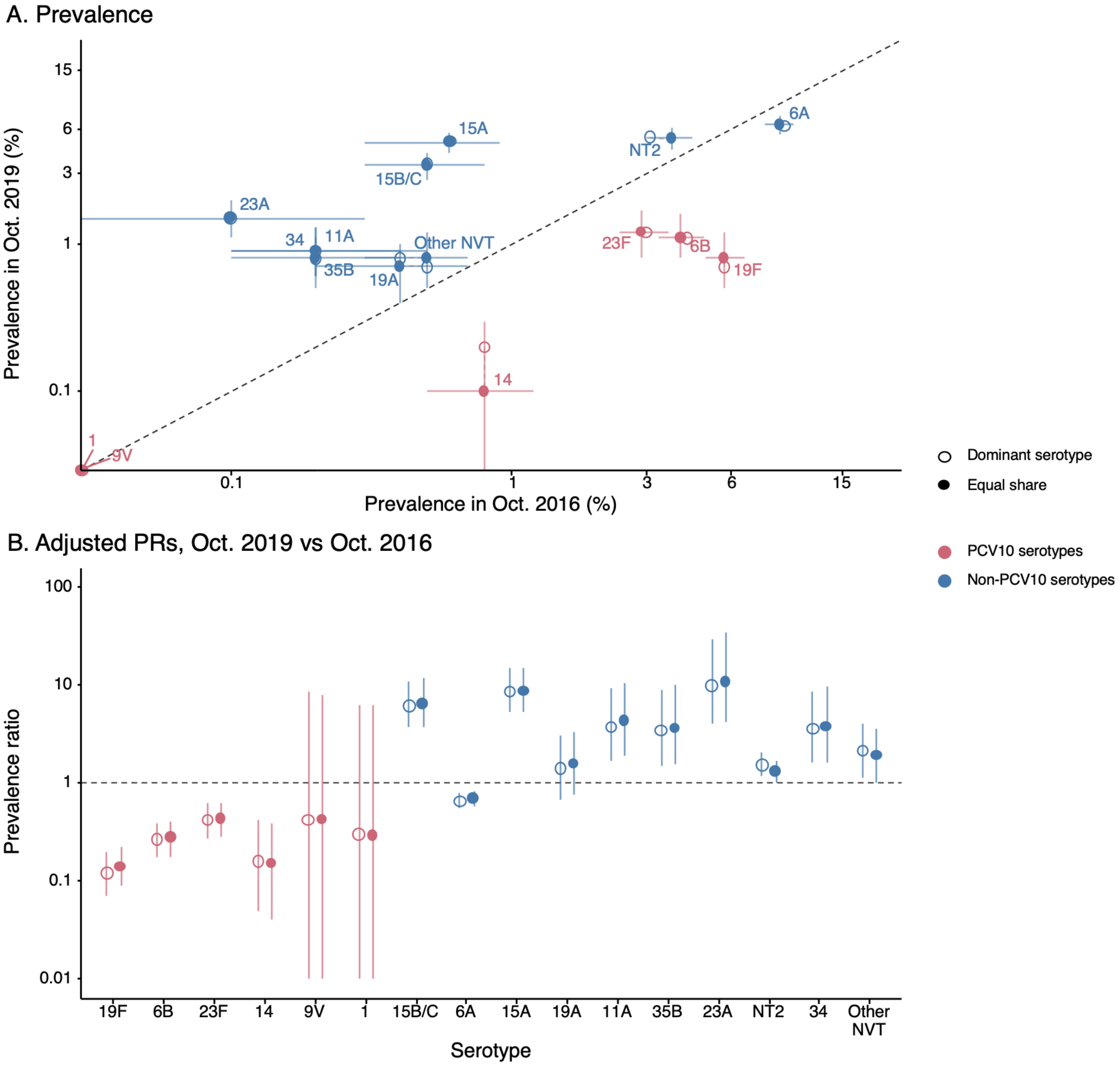


**Figure S5. Serotype-specific replacement patterns were consistent under dominant serotype and equal share allocation approaches.**

(A) Serotype-specific carriage prevalence among children aged 4-24 months in October 2016 and October 2019, estimated using the dominant serotype and equal share approaches. The diagonal dashed line indicates equal prevalence in the two surveys. Light-grey dotted lines connect estimates for the same serotype obtained using the two approaches. (B) Adjusted prevalence ratios (aPRs) comparing October 2019 with October 2016 for individual pneumococcal serotypes. The horizontal dashed line indicates no change from baseline (aPR = 1). Points represent posterior medians and error bars represent 95% credible intervals. Arrowheads indicate 95% CrIs extending beyond the displayed y-axis range. Open circles indicate estimates from the dominant serotype approach, and filled circles indicate estimates from the equal share approach. PCV10 serotypes are shown in red and non-PCV10 serotypes in blue. Both axes in panel A and the y-axis in panel B are shown on a $\log_{10}$ scale.

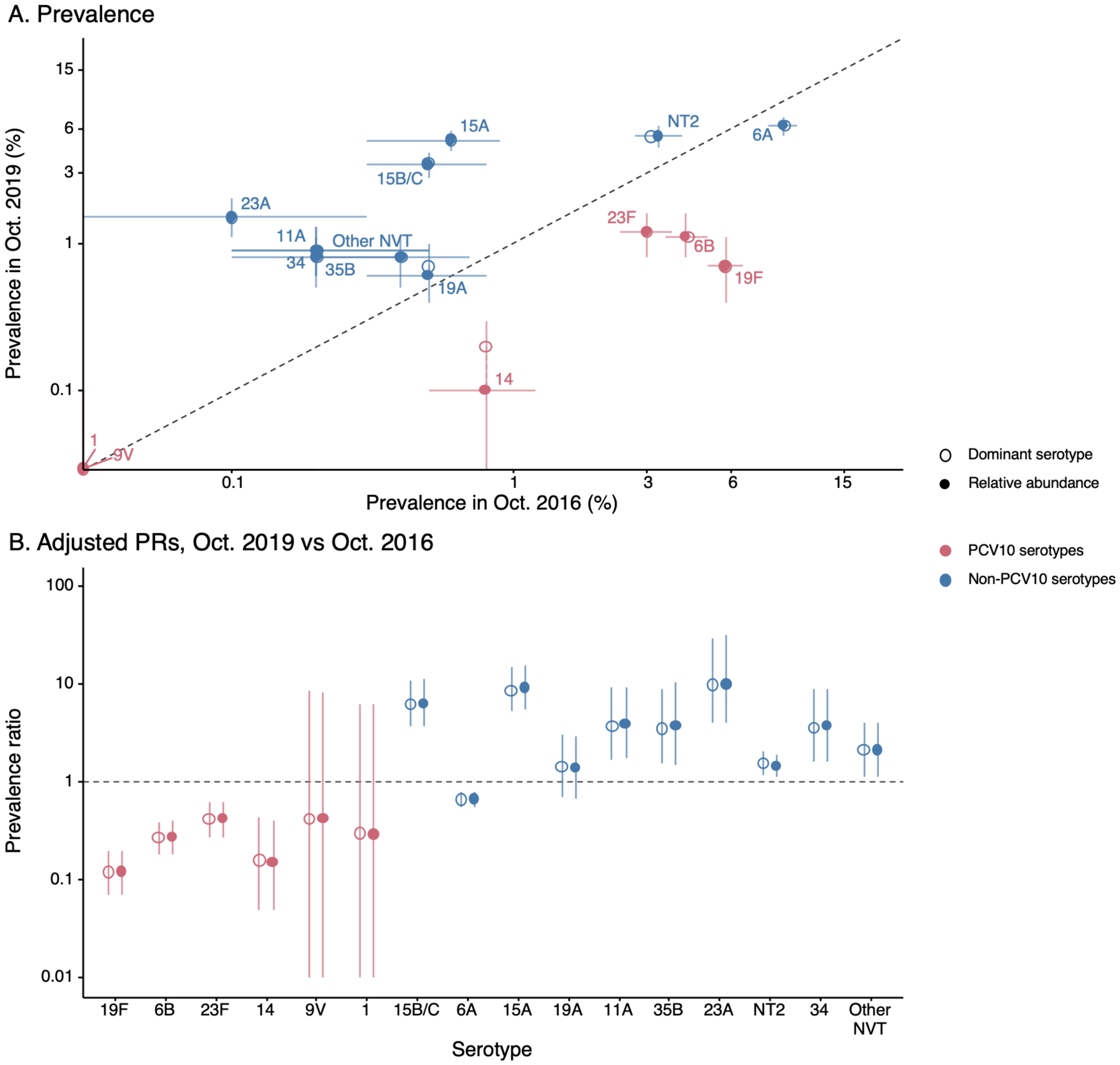



**Figure S6. Serotype-specific replacement patterns were consistent under dominant serotype and relative abundance allocation approaches.**

(A) Serotype-specific carriage prevalence among children aged 4-24 months in October 2016 and October 2019, estimated using the dominant serotype and relative abundance approaches. The diagonal dashed line indicates equal prevalence in the two surveys. Light-grey dotted lines connect estimates for the same serotype obtained using the two approaches. (B) Adjusted prevalence ratios (aPRs) comparing October 2019 with October 2016 for individual pneumococcal serotypes. The horizontal dashed line indicates no change from baseline (aPR = 1). Points represent posterior medians and error bars represent 95% credible intervals. Arrowheads indicate 95% CrIs extending beyond the displayed y-axis range. Open circles indicate estimates from the dominant serotype approach, and filled circles indicate estimates from the relative abundance approach. PCV10 serotypes are shown in red and non-PCV10 serotypes in blue. Both axes in panel A and the y-axis in panel B are shown on a $\log_{10}$ scale.

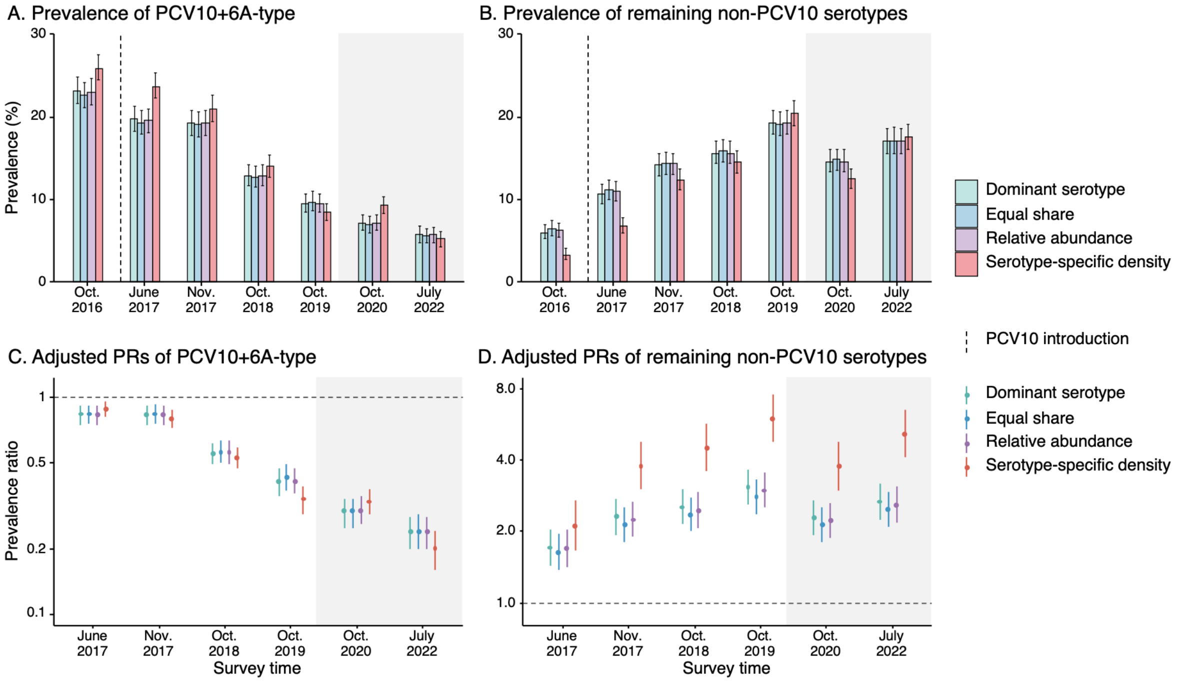


**Figure S7. Reclassifying serotype 6A as a vaccine-associated type showed a consistent decline in vaccine-associated carriage and expansion of the remaining non-PCV10 serotypes.**

Carriage prevalences of (A) PCV10+6A-type and (B) remaining non-PCV10 serotypes from October 2016 to July 2022 were estimated using four allocation approaches to account for multiple serotype carriage. Adjusted prevalence ratios (aPRs) for (C) PCV10+6A-type and (D) remaining non-PCV10 serotypes are shown for each post-PCV10 survey compared with the October 2016 survey. In this sensitivity analysis, serotype 6A was reclassified as a vaccine-associated type to assess potential cross-protection from PCV10. The y-axes in panels C and D are displayed on a $\log_{10}$ scale. Bars and points represent posterior medians, and error bars represent 95% credible intervals. The vertical dashed line indicates PCV10 introduction, and the grey shaded region denotes the COVID-19 pandemic period.

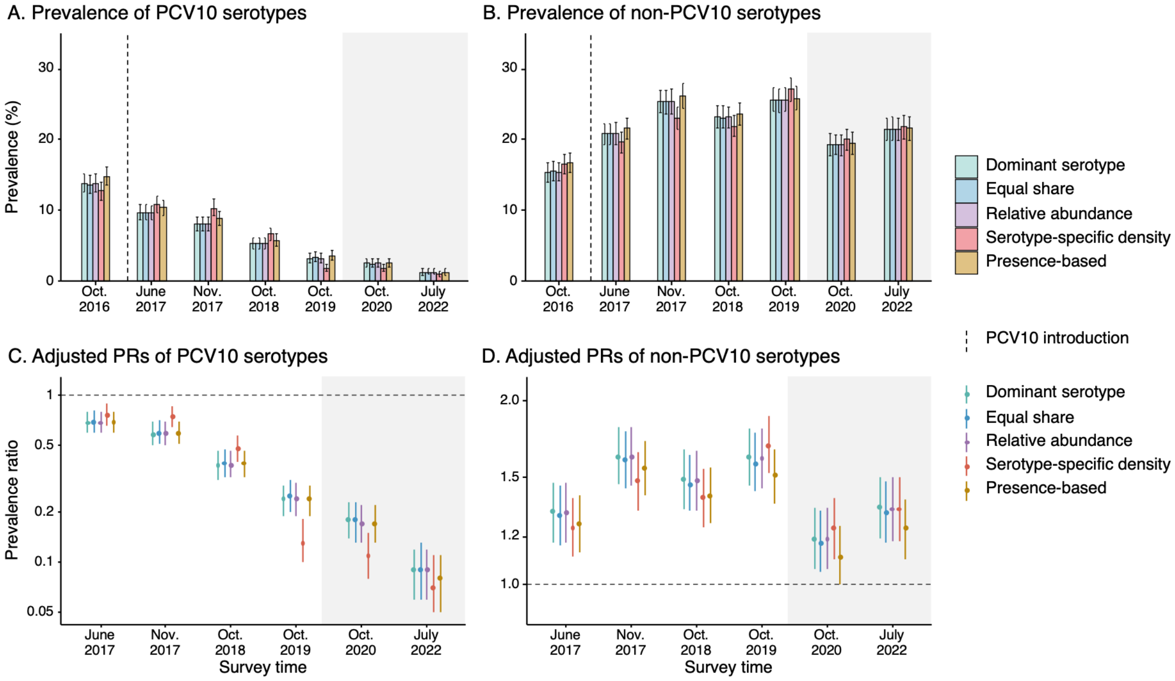


**Figure S8. Presence-based analysis produced temporal patterns consistent with the four allocation approaches.**

Carriage prevalences of (A) PCV10 serotypes and (B) non-PCV10 serotypes from October 2016 to July 2022 were estimated using four allocation and presence-based approaches to account for multiple serotype carriage. Adjusted prevalence ratios (aPRs) for (C) PCV10 serotypes and (D) non-PCV10 serotypes are shown for each post-PCV10 survey compared with the October 2016 survey. Under the presence-based approach, a child carrying both a PCV10 and a non-PCV10 serotype was counted in both groups, rather than fractionally allocated within multiple serotype carriage. The y-axes in panels C and D are displayed on a $\log_{10}$ scale. Bars and points represent posterior medians, and error bars represent 95% credible intervals. The vertical dashed line indicates PCV10 introduction, and the grey shaded region denotes the COVID-19 pandemic period.

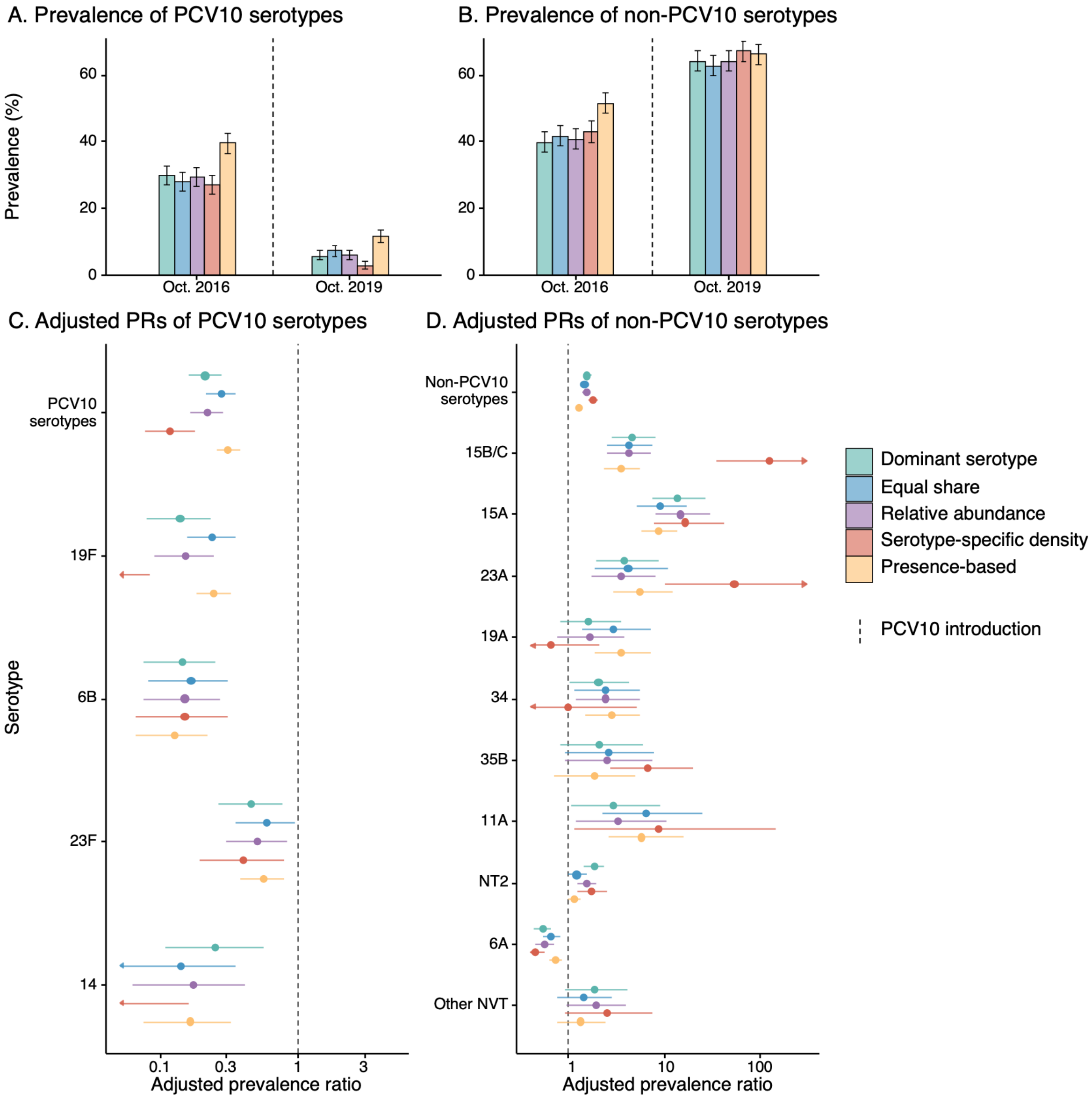


**Figure S9. Estimated serotype replacement differed more across analytical approaches in an empirical-resampling high-carriage, high multiple serotype carriage simulation.**

Carriage prevalences of (A) PCV10 serotypes and (B) non-PCV10 serotypes in October 2016 and October 2019 were estimated using the four allocation approaches and the presence-based approach. Adjusted prevalence ratios (aPRs) for (C) PCV10 serotypes and (D) non-PCV10 serotypes, and by individual serotype, are shown for October 2019 compared with October 2016. Bars and points represent posterior medians, and error bars represent 95% credible intervals. The vertical dashed line in panels A and B indicates PCV10 introduction, whereas the dashed line in panels C and D indicates no change (aPR=1). The x-axes in panels C and D are displayed on a $\log_{10}$ scale.

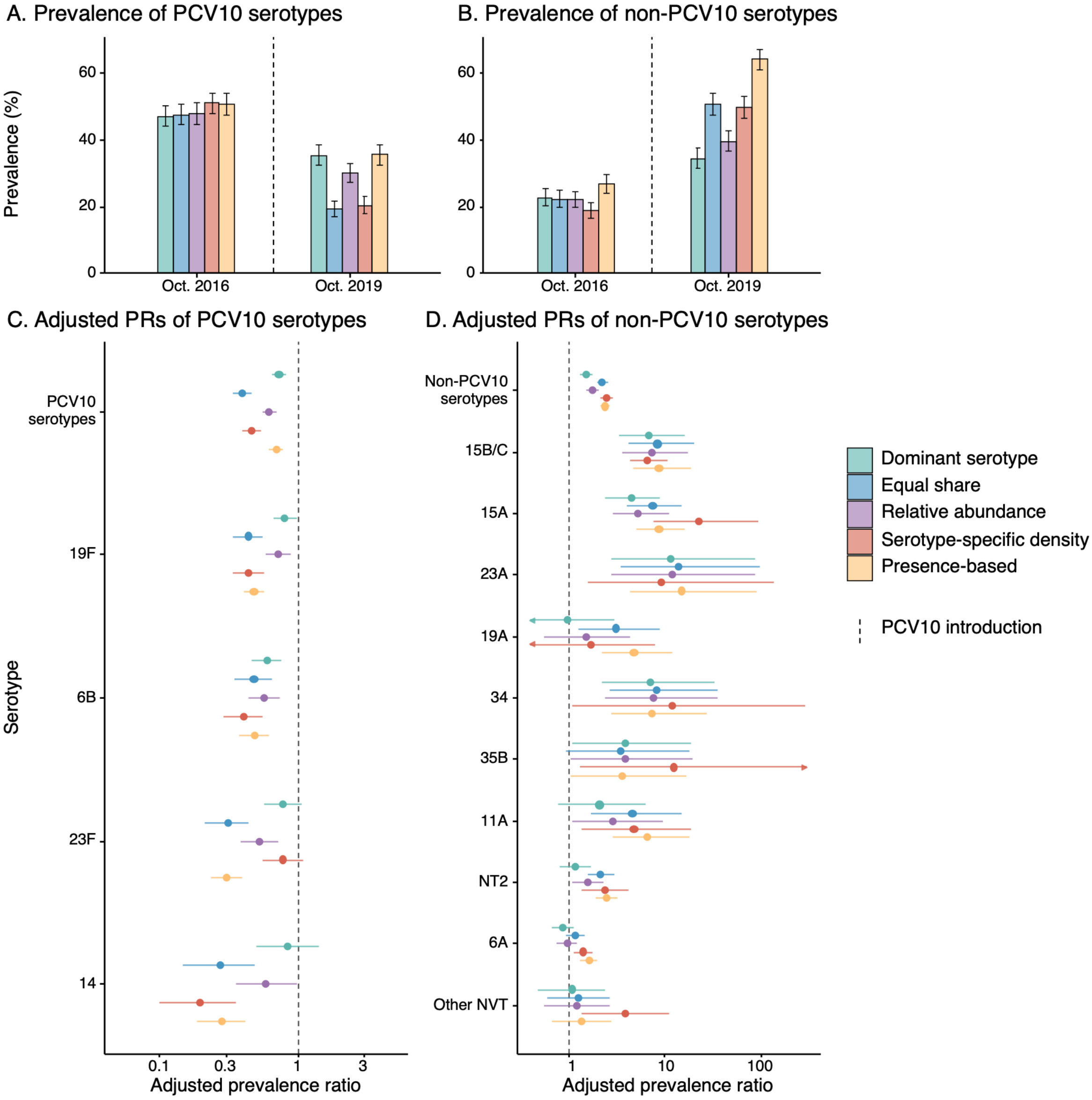



**Figure S10. Estimated serotype replacement differed more across analytical approaches when post-PCV non-PCV10 replacement was concentrated among minority serotypes.**

Carriage prevalences of (A) PCV10 serotypes and (B) non-PCV10 serotypes in October 2016 and October 2019 were estimated using the four allocation approaches and the presence-based approach. Adjusted prevalence ratios (aPRs) for (C) PCV10 serotypes and (D) non-PCV10 serotypes, and by individual serotype, are shown for October 2019 compared with October 2016. Bars and points represent posterior medians, and error bars represent 95% credible intervals. The vertical dashed line in panels A and B indicates PCV10 introduction, whereas the dashed line in panels C and D indicates no change (aPR=1). The x-axes in panels C and D are displayed on a $\log_{10}$ scale.

### References


1. Yoshida LM, Flasche S, Mulholland K, et al. Evaluation of the effect of reduced-dose pneumococcal conjugate vaccine schedules on vaccine serotype carriage in children and their caretakers in a naive population in Vietnam: Protocol for a cluster randomized non-inferiority trial. *Gates Open Res* 2023; **7**: 110.
2. Yoshida LM, Toizumi M, Nguyen HAT, et al. Effect of a Reduced PCV10 Dose Schedule on Pneumococcal Carriage in Vietnam. *N Engl J Med* 2024; **391**(21): 1992-2002.
3. Satzke C, Turner P, Virolainen-Julkunen A, et al. Standard method for detecting upper respiratory carriage of *Streptococcus pneumoniae*: updated recommendations from the World Health Organization Pneumococcal Carriage Working Group. *Vaccine* 2013; **32**(1): 165-79.
4. Vehtari A, Gelman A, Simpson D, Carpenter B, Bürkner P-C. Rank-normalization, folding, and localization: An improved $\hat{R}$ for assessing convergence of MCMC (with discussion). *Bayesian Anal* 2021; **16**(2): 667-718.
5. von Mollendorf C, Mungun T, Ulziibayar M, et al. Effect of pneumococcal conjugate vaccine six years post-introduction on pneumococcal carriage in Ulaanbaatar, Mongolia. *Nat Commun* 2024; **15**(1): 6577.
6. Dunne EM, Satzke C, Ratu FT, et al. Effect of ten-valent pneumococcal conjugate vaccine introduction on pneumococcal carriage in Fiji: results from four annual cross-sectional carriage surveys. *Lancet Glob Health* 2018; **6**(12): e1375-e85.
7. Chan J, Nguyen CD, Lai JYR, et al. Determining the pneumococcal conjugate vaccine coverage required for indirect protection against vaccine-type pneumococcal carriage in low and middle-income countries: a protocol for a prospective observational study. *BMJ Open* 2018; **8**(5): e021512.
8. Britton KJ, Pickering JL, Pomat WS, et al. Lack of effectiveness of 13-valent pneumococcal conjugate vaccination against pneumococcal carriage density in Papua New Guinean infants. *Vaccine* 2021; **39**(38): 5401-9.
9. Ford RL, Neal EFG, Sapura J, et al. Association between village coverage of 13-valent pneumococcal conjugate vaccine and vaccine-type pneumococcal carriage among children aged 0-59 months with pneumonia in Papua New Guinea: an observational study. *Vaccine: X* 2026; **30**: 100811.
10. Kamng'ona AW, Hinds J, Bar-Zeev N, et al. High multiple carriage and emergence of *Streptococcus pneumoniae* vaccine serotype variants in Malawian children. *BMC Infect Dis* 2015; **15**: 234.
